# The Centenarians Healthy Longevity Index: A Multidimensional Framework for Phenotypic Characterization of Successful Aging

**DOI:** 10.64898/2026.12.28.26371551

**Authors:** Viviana Aya, Natali Mercado Solorzano, María José Díaz Gutiérrez, Isaura Torres Gomez, Miguel Osorio-Solórzano, Simón Gil-Castaño, Oscar Mauricio Gómez, Sandra Milena Castelblanco-Toro, Andres Cadena Bonfanti, Juan Esteban Gallo, Daniel Pardo, Mónica P. Cala, Juan-Manuel Anaya

## Abstract

Healthy aging is multidimensional, but in extreme longevity it is often assessed with single functional measures that overlook biological aging. It remains unclear whether functional, cognitive, metabolic, and molecular dimensions of aging co-vary in centenarians. A Centenarians Healthy Longevity Index (CHLI) was constructed in 163 centenarians (median age 101 years; 71.6% women) by integrating four domains based on clinical and biological characteristics: physical function (D1), molecular biological aging (D2), cognitive-psychological status (D3), and metabolic-nutritional status (D4). Internal consistency prior to aggregation was evaluated. Domains were combined using principal component analysis, except D2, which was modeled as a formative composite. We assessed internal structure, convergent correlates, robustness to excluding domains, and association with mortality with bootstrap validation. D1, D3, and D4 showed acceptable-to-excellent internal consistency (Cronbach’s α 0.625–0.874), whereas D2 did not (α 0.137). D1, D3, and D4 were moderately correlated (Spearman’s rho 0.36–0.61), while molecular biomarkers were weakly related to them (all |rho| < 0.18; nonsignificant after correction for multiple testing). The CHLI remained stable when D2 was excluded (rho 0.92) and was not a proxy for inflammation. Higher baseline CHLI scores were associated with better survival (odds ratio 0.38 per standard deviation; 95% confidence interval 0.23–0.65; optimism-corrected c-index 0.745), although physical function alone discriminated mortality equally well. The CHLI captures coordinated variation across physical, cognitive-psychological, and metabolic-nutritional aging, whereas blood-based molecular markers showed no detectable association with these domains. Available as a Python package and web calculator, the CHLI offers a reproducible framework for phenotypic characterization and external validation.

## 1. Introduction

The aging population is accelerating globally, with the number of individuals aged 100 years or older projected to grow substantially over the coming decades [1]. Centenarians, individuals who reach or exceed 100 years of age, represent the most resilient end of the human aging spectrum and constitute a natural model for studying the determinants of healthy longevity [2–4]. However, the rigorous, multidimensional quantification of health in this population poses a first-order methodological challenge. Instruments designed for the general elderly population frequently exhibit ceiling or floor effects in centenarian cohorts, and unidimensional functional indices fail to capture critical dimensions of aging such as cellular biological status, cognitive-affective well-being, and metabolic resilience [5–8].

Healthy longevity is inherently multidimensional. Frameworks such as the World Health Organization’s concept of intrinsic capacity [9] and the emerging operationalizations of successful aging [3, 10–12] recognize that physical function, cognitive status, psychological well-being, and biological aging do not necessarily co-vary; particularly in populations of extreme longevity, where limited redundancy between functional limitation and preserved cellular biology has been documented as a distinct phenotype termed late-life morbidity compression [11, 12].

Colombia has assembled a large centenarian cohort in Latin America within the Colombian Centenarian project, a population that remains under-represented in the extreme-longevity literature [13]. This cohort currently comprises 163 individuals aged 100 years or older from five departments (Bolívar, Atlántico, Valle del Cauca, Bogotá, and Sucre), with comprehensive clinical, biological, and neuropsychological data organized across eight aging domains.

Here we construct and characterize the Centenarians Healthy Longevity Index (CHLI), a multidimensional construct derived through hierarchical principal component analysis (PCA) that summarizes 23 clinical and biological variables across four aging domains. Rather than proposing a predictive biomarker of longevity, our aim is to provide a transparent, reproducible framework for the phenotypic characterization of centenarians and to examine how the functional, cognitive, metabolic, and molecular biological dimensions of health relate to one another in extreme old age. We describe the computational pipeline and statistical framework used to construct the index, characterize its internal structure, and assess its convergent validity against independent clinical variables. Here we find that the molecular biological dimension is the least redundant relative to the functional, cognitive, and metabolic dimensions, indicating that in centenarians biological aging cannot be inferred from functional status.

## 2. Materials and Methods

### 2.1 Study design and cohort

This is a cross-sectional study of a convenience sample of Colombian centenarians recruited across five departments. Inclusion criteria were certified age ≥ 100 years, written informed consent (participant or legal representative), and completion of at least one full clinical evaluation [13]. Previous published data on phenotypic age, cytokine profiles, and other biological parameters were included in this analysis [14]. The same cohort has also been used to study factors associated with depressive symptoms [15]. Ethical approval was granted by the Ethics Committee of the Universidad de la Costa (Acta No. 265, September 22, 2025) for the research project “Longevity in Colombia: A Translational Model Based on Centenarians for Healthy Aging Science”. The sample comprised 163 participants (71.6% women; median age 101 years, interquartile range 100–103). The study was conducted in accordance with the Declaration of Helsinki. Sex was recorded as sex assigned at birth (female/male) from national identity documents; gender identity was not collected, and sex is therefore used throughout this article as a biological variable and modeled as a covariate where indicated.

All analyses were performed on the cohort master dataset, containing 708 variables per participant, including functional scales, biochemical markers, neuropsychological assessments, and molecular biological indicators.

### 2.2 Biological Sample Processing and DNA Extraction

Peripheral blood samples were collected in EDTA tubes. Total genomic DNA was extracted from leukocytes using the salting-out method [16]. DNA concentration and purity were determined by microvolume spectrophotometry (NanoDrop™ One, Thermo Fisher Scientific), with acceptable A260/A280 ratios between 1.8-2.0. DNA integrity was verified by 1% agarose gel electrophoresis.

### 2.3 Leukocyte Telomere Length Quantification

Relative leukocyte telomere length (LTL) was measured using monochrome multiplex quantitative PCR (MMqPCR) as described by Cawthon [17], with modifications. Telomeric (T) sequences and the single-copy reference gene 36B4 (S) were co-amplified in duplicate reactions using SYBR Green chemistry on a CFX96 Real-Time PCR Detection System (Bio-Rad Laboratories, Hercules, CA, USA). The telomere-to-single-copy gene (T/S) ratio was calculated using the comparative ΔΔCq method. Inter-assay coefficient of variation was maintained below 10%.

### 2.4 Mitochondrial DNA Copy Number Quantification

Mitochondrial DNA copy number (mtDNAcn) was quantified using the Absolute Human Mitochondrial DNA Copy Number Quantification qPCR Assay Kit (ScienCell Research Laboratories), following manufacturer’s instructions. A nuclear-encoded single-copy gene (100 bp fragment of chromosome 17) and a conserved mitochondrial DNA region were amplified simultaneously. A reference genomic DNA sample with predetermined mtDNA copy number (724 ± 16 copies/cell) was included for absolute quantification. Reactions were performed in triplicate, and mtDNAcn was calculated using the ΔΔCq method [18].

### 2.5 Domain structure and variable selection

The CHLI was structured around four of the aging domains documented in the cohort: physical function (D1), molecular biological aging (D2), cognitive-psychological status (D3), and metabolic-nutritional status (D4). Each represents a distinct dimension of healthy aging (Table 1). From the 708 variables in the master dataset, 23 were considered across these four domains; variable selection within each domain was guided by the scientific literature on successful aging [13] and by data availability in the cohort. Four of these variables were subsequently removed after the reliability screening described in Section 2.5.1, leaving 19 in the final index. For each domain, all variables were oriented such that higher values correspond to better health status (see Section 2.6.1 for polarity inversion details).

**Table 1.** CHLI domains, included variables, polarity, missingness per variable (%), effective sample size, and whether each variable entered the domain score. Four variables were measured and are reported here but excluded from the index after the reliability screening described in Section 2.5.1: GAI-SF in D3, and vitamin D, vitamin B12 and serum creatinine in D4. (+) higher is better; (inv.) variable inverted so that higher is better. (+)* BMI distance to optimum was computed as -|BMI - 24| kg/m2.

| **Variable** | **Polarity** | **Missing (%)** | **N** | **In index** |
|---|---|---|---|---|
| **D1 · Physical function** |  |  |  |  |
| Barthel index | (+) | 1 | 162 | Yes |
| Lawton–Brody scale (LyB) | (+) | 0 | 163 | Yes |
| SPPB | (+) | 2 | 159 | Yes |
| Handgrip dynamometry | (+) | 6 | 154 | Yes |
| Frailty score | (inv.) | 5 | 155 | Yes |
| Sarcopenia classification | (inv.) | 0 | 163 | Yes |
| **D2 · Molecular biological aging** |  |  |  |  |
| mtDNA-CN | (+) | 10 | 146 | Yes |
| Leukocyte telomere length | (+) | 29 | 116 | Yes |
| Phenotypic age | (inv.) | 31 | 112 | Yes |
| **D3 · Cognitive–psychological** |  |  |  |  |
| MMSE | (+) | 15 | 138 | Yes |
| CDR | (inv.) | 9 | 149 | Yes |
| Yesavage GDS | (inv.) | 7 | 152 | Yes |
| GAI-SF (anxiety) | (inv.) | 6 | 153 | No |
| SWLS | (+) | 9 | 148 | Yes |
| ISI | (inv.) | 3 | 158 | Yes |
| **D4 · Metabolic–nutritional** |  |  |  |  |
| MNA | (+) | 1 | 161 | Yes |
| BMI, distance to optimum | (+)* | 4 | 157 | Yes |
| Hemoglobin | (+) | 9 | 149 | Yes |
| Serum albumin | (+) | 28 | 118 | Yes |
| Vitamin D | (+) | 12 | 143 | No |
| Vitamin B12 | (+) | 12 | 143 | No |
| CRP | (inv.) | 11 | 145 | Yes |
| Serum creatinine | (inv.) | 10 | 146 | No |

Domain D1 (Physical Function) comprised six variables capturing functional independence and physical performance: Barthel index (0–100, higher = more independent) [7, 19]; Lawton-Brody scale (LyB; 0–7) [20, 21]; Short Physical Performance Battery (SPPB; 0–12) [5, 22]; handgrip dynamometry (kg) [23]; frailty score (inverted) [24]; and sarcopenia classification (inverted) [25]. Mean missingness was 2.2%.

Domain D2 (Molecular Biological Aging) included three biomarkers: mitochondrial DNA copy number (mtDNA-CN), a marker of mitochondrial function and cellular aging [26]; leukocyte telomere length [27]; and sex- and age-adjusted phenotypic age residual (pheno_age_age_sex_invnorm_r; inverted), derived from the Levine phenotypic age algorithm [28]. This domain had the highest missingness (per variable: mtDNA-CN 10%, leukocyte telomere length 29%, phenotypic age 31%). Of 163 participants, 83 (51%) had all three biomarkers observed and 11 (7%) had none, receiving a domain score produced entirely by median imputation. Unlike the other three domains, D2 was treated as a formative composite rather than a reflective scale. Mitochondrial content, replicative history and clinical chemistry are distinct hallmarks of aging; they index the same construct without being expected to covary. Section 2.5.1 reports the measurement properties that led to this decision, and Section 2.6.3 the aggregation rule that follows from it.

Domain D3 (Cognitive-Psychological Status) included five instruments: Mini-Mental State Examination (MMSE; 0–30) [29]; Clinical Dementia Rating Sum of Boxes (CDR-SB; inverted) [30]; Yesavage Geriatric Depression Scale (inverted) [31]; Satisfaction With Life Scale (SWLS; 5–35) [32]; and Insomnia Severity Index (ISI; inverted) [33]. The Geriatric Anxiety Inventory–Short Form (GAI-SF) [34] was assessed in the cohort and is reported in Table 1 but did not enter the domain score (Section 2.5.1). Mean missingness among the retained instruments was 8.6%.

Domain D4 (Metabolic-Nutritional Status) included five variables: Mini Nutritional Assessment (MNA) [35]; body mass index (BMI, transformed as the absolute distance to an optimal value; see Section 2.6.1); hemoglobin; serum albumin [36]; and C-reactive protein (CRP; inverted). Vitamin D, vitamin B12 and serum creatinine were measured and are reported in Table 1 but did not enter the domain score (Section 2.5.1). Mean missingness among the retained variables was 10.4%.

#### 2.5.1 Reliability screening of the domain scales

Before aggregation, the internal consistency of each domain was examined with Cronbach’s alpha and McDonald’s omega (from a one-factor maximum-likelihood model fitted to convergence) on complete cases, with 95% confidence intervals obtained by bootstrapping with 2000 replications. The corrected item-total correlation of every variable was examined as well, computed as the Spearman correlation between the standardized, polarity-aligned variable and the sum of the remaining variables of its domain, on complete cases. Variables whose corrected item-total correlation fell below 0.20 were removed from their domain score, a conventional threshold for items that do not contribute to a scale. Four variables met this criterion: GAI-SF in D3 (r = 0.087) and vitamin D (r = 0.139), vitamin B12 (r = −0.064) and serum creatinine (r = −0.042) in D4. The last two correlated negatively with the remainder of their own domain. All four are retained in Table 1 and in the released dataset and are excluded only from the index itself.

After this screening, D1 showed excellent internal consistency (alpha = 0.874, 95% CI 0.839 to 0.900; omega = 0.876), D3 was acceptable (alpha = 0.768, 95% CI 0.696 to 0.816; omega = 0.772) and D4 moderate (alpha = 0.625, 95% CI 0.492 to 0.713; omega = 0.643). D2 behaved differently: its three biomarkers were essentially uncorrelated with one another (mean inter-item Pearson correlation 0.055 on complete cases, n = 83), giving alpha = 0.137 (95% CI −0.248 to 0.398) and omega = 0.269. A simulation of three independent variables at the same complete-case sample size (n = 83, 3000 replications) placed this value at the 79th percentile of the null distribution. The internal consistency of D2 is therefore not distinguishable from that of three unrelated measurements. We read this as evidence that D2 is formative rather than reflective, and the aggregation rule in Section 2.6.3 was changed accordingly. The consequences for interpretation are discussed in Section 4.

### 2.6 Computational pipeline

The full analysis was implemented in Python 3.x [37] within a Jupyter Notebook environment, ensuring complete reproducibility and traceability. Core packages: pandas for tabular data management; numpy for vectorized operations; scikit-learn [38] (sklearn) for imputation (SimpleImputer), standardization (StandardScaler), and dimensionality reduction (PCA); SciPy (scipy.stats) for non-parametric tests (spearmanr, mannwhitneyu); and statsmodels (statsmodels.stats.multitest) for multiple testing correction. Visualization used matplotlib and seaborn. The pipeline was organized into six sequential functional blocks (Fig. 1). It was subsequently reimplemented as an open-source package that reproduces the estimates reported here (Section 2.9).

**Fig. 1.**
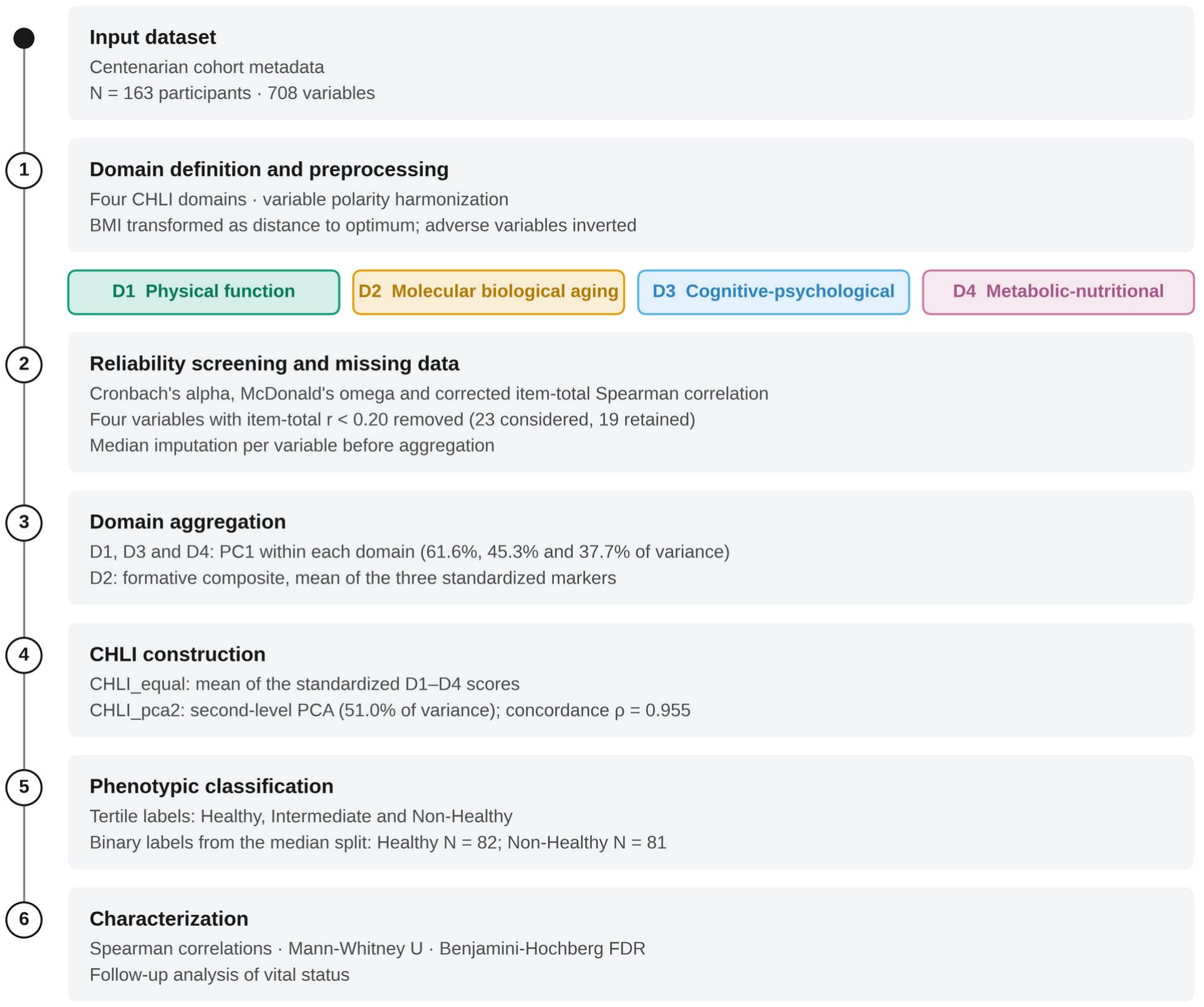
Computational pipeline of the CHLI. Schematic flowchart of the six sequential processing blocks: (1) domain definition and preprocessing; (2) reliability screening and missing data handling; (3) domain aggregation, by PC1 for D1, D3 and D4 and as a formative mean of standardized markers for D2; (4) domain-score standardization and CHLI construction; (5) phenotypic labeling; (6) characterization and follow-up analysis of vital status

#### 2.6.1 Variable preparation and polarity alignment

A fundamental requirement for the PCA-based domain aggregation is that higher values consistently correspond to better health across all variables. Variables for which higher values indicate worse status were inverted (multiplied by −1) prior to any scaling (the final frailty score and the final sarcopenia classification) (D1); the sex- and age-adjusted phenotypic age residual (D2); the final scores of the CDR-SB, the Yesavage Geriatric Depression Scale, the GAI-SF, and the ISI (D3); and CRP and creatinine (D4). Variable directionality was verified by inspecting the PCA loadings after domain decomposition. All loadings within a domain are expected to share the same sign if the domain measures a unidirectional health construct.

BMI was not used directly. Instead, it was transformed as the negative absolute distance to an optimal reference value of 24 kg/m²: BMI_dist = −|BMI − 24|. This transformation penalizes both underweight and overweight symmetrically; a methodologically appropriate decision in centenarians, given the documented J-shaped association between BMI and mortality in this age group [39, 40].

#### 2.6.2 Missing data imputation

Each variable was first standardized on its observed values (zero mean, unit variance, with the sample standard deviation), and median imputation was then applied variable by variable to the standardized values, prior to each intra-domain PCA. This conservative strategy was chosen for its robustness to asymmetric distributions and outliers, both common in geriatric biomarkers, and its established use in PCA with moderate missingness (< 30%) [41]. Variables with > 30% missingness were excluded from the PCA-based domain scores. The phenotypic age residual (31% missing) is the one variable above this threshold that enters the index, and it does so through the formative D2 composite (Section 2.6.3) rather than through a PCA; its missingness is reported in Table 1 and discussed in Section 4.

#### 2.6.3 Intra-domain PCA

For D1, D3 and D4, PCA was applied to the standardized, imputed variables (PCA(n_components=1)). Only the first principal component (PC1) was retained, representing the axis of maximum shared variance within the domain; the most parsimonious summary of the information contained in that variable set. This approach is preferred over simple averaging for reflective scales because it accounts for the heterogeneous scales and variances of the constituent variables. High-variance items are thereby prevented from dominating the composite score [42–44]. D2 was aggregated differently. PCA extracts common variance, and the reliability screening showed that D2 has almost none to extract (Section 2.5.1). Applying PC1 to three mutually uncorrelated biomarkers would weight them by an axis with no substantive meaning. The D2 score is therefore the arithmetic mean of its three standardized biomarkers, which is the aggregation rule appropriate to a formative composite and assigns each hallmark the same weight by design.

PCA was preferred over exploratory factor analysis (EFA) for the three reflective domains for three reasons: 1) PCA maximizes explained observed variance without imposing a latent error structure; 2) with small variable sets (5–6 per domain), PCA and single-factor EFA solutions converge [42–44]; 3) PCA solutions are unique and require no rotation criteria. A minimum variance threshold of 20% explained by PC1 was set as a quality criterion. Failure to meet it would indicate that the domain variables do not share a coherent construct and would trigger variable revision. The three reflective domains exceeded this threshold (D1: 61.6%; D3: 45.3%; D4: 37.7%). The criterion does not apply to D2, which is not aggregated by PCA.

#### 2.6.4 Domain-score aggregation: CHLI construction

The four domain PC1 scores were standardized again (zero mean, unit variance) to equalize their scales before combination. Two index versions were computed and compared:

-CHLI_equal: arithmetic mean of the four standardized domain scores (equal weight of 0.25 per domain). This version prioritizes methodological transparency and inter-cohort reproducibility; it does not require parameter estimation from the data and is directly comparable across studies.

-CHLI_pca2: a second-level PCA applied to the 4 × 163 matrix of standardized domain scores. The PC1 of this second PCA is an empirically weighted composite score, with weights determined by the covariance structure among domains. The PC1 loadings of the second-level PCA, which reflect the contribution of each domain to the composite score, were: D1 = 0.602, D2 = 0.143, D3 = 0.559, D4 = 0.552. The low weight of D2 reflects its weak association with the other three domains (see Results). This second-level PCA explained 51.0% of total inter-domain variance.

#### 2.6.5 Phenotypic labeling strategy

Two grouping variables were derived from CHLI_equal: 1) a trichotomous variable based on tertile cut-points (Healthy: CHLI ≥ P67; Non-Healthy: CHLI ≤ P33; Intermediate: remainder), yielding approximately balanced groups (N = 55 Healthy, 53 Intermediate, 55 Non-Healthy; cut-points P33 = −0.300, P67 = 0.289); and 2) a binary variable based on the median (Healthy: CHLI ≥ median, N = 82; Non-Healthy: N = 81), used for group comparison analyses. The binary variable is designated phenotype_CHLI_label throughout. Percentiles were computed by linear interpolation, and the comparisons with the cut-points were made on values rounded to ten decimal places, so that a participant whose score coincides with a cut-point is assigned by the rule as written rather than by floating-point error. With n = 163, both tertile cut-points fall on observed scores, and the two participants located on them are classified in the extreme groups.

### 2.7 Statistical evaluation

#### 2.7.1 Convergent validity against independent clinical variables

Convergent validity was assessed against clinical variables not used to construct the index. Because the biomarkers of the biological aging domain (mtDNA-CN, telomere length, phenotypic age) are themselves index constituents, correlating the CHLI with them would be circular; we therefore evaluated independent anchors. Systolic and diastolic blood pressure and a panel of circulating inflammatory and metabolic markers (IL-6, TNF-α, ferritin, total cholesterol, hepatic enzymes, TSH, and HbA1c, among others). Associations with the continuous CHLI_equal score were assessed by Spearman correlation and differences between the median-based Healthy and Non-Healthy phenotypes by Mann-Whitney U tests, with Benjamini-Hochberg False Discovery Rate (FDR) correction across the panel. In a secondary, exploratory analysis, the three constituents and the composite score of the biological aging domain (D2) were tested against a broader immunological panel (cytokines and autoantibodies) using Spearman correlation on log1p-transformed values for continuous cytokines, a two-part model for cytokines with excess zeros, and Mann-Whitney tests for autoantibodies, with adjustment for sex and chronological age and FDR correction. Known-groups validity was additionally assessed against four clinical indicators recorded in the cohort but not used to construct the index: self-perceived health, number of chronic diseases, Fried frailty status, and sarcopenia classification. The number of chronic diseases was computed as the count of the eight physician-recorded conditions available for all 163 participants: hypertension, cardiovascular disease, neurological disorder, pulmonary disease, renal disease, thyroid disease, dyslipidemia and cancer. These indicators were analyzed using Spearman correlation with the continuous CHLI_equal score and Mann-Whitney U tests between the Healthy and Non-Healthy phenotypes. Self-perceived health and the chronic-disease count are independent of the index, although the latter depends on how thoroughly each participant has been investigated, whereas Fried frailty and sarcopenia share physical-performance inputs (grip strength, gait speed) with domain D1 and are therefore reported as supportive rather than fully independent anchors.

#### 2.7.2 Mann-Whitney U test and FDR correction

Group differences in biological aging biomarkers between Healthy and Non-Healthy participants (binary median-based classification) were assessed by the Mann-Whitney U test (Wilcoxon rank-sum test), implemented via *scipy.stats.mannwhitneyu* (two-sided). This non-parametric test was preferred over Student’s t-test because molecular biomarkers (telomeres, mtDNA-CN, inflammatory cytokines) typically exhibit right-skewed distributions with substantial positive skewness (> 1), violating t-test normality assumptions [45–47]. Multiple testing correction was applied using the Benjamini-Hochberg FDR method (*multipletests(method=’fdr_bh’)*, statsmodels), which controls the expected proportion of false discoveries among rejected hypotheses and is more powerful than Bonferroni correction when hypotheses are correlated [47]. FDR correction was applied across all six biomarkers tested simultaneously.

#### 2.7.3 Sensitivity analysis

The robustness of the CHLI to the availability of the biological domain (D2) was evaluated by recomputing CHLI_equal after excluding D2 (CHLI_noBio). D1, D3, and D4 PC1 scores from the original pipeline were retained unchanged; no refitting was performed on the remaining domains. The resulting scores were compared with the full CHLI_equal by Spearman correlation, and binary label concordance (proportion of agreement) was computed. A pre-specified robustness threshold of r > 0.85 was adopted; failure would indicate that the CHLI’s validity is contingent on biological data availability; a practically important concern given the higher missingness of D2. In addition, because two D2 biomarkers carry 29–31% missingness, the inter-domain Spearman correlation matrix was recomputed on complete cases (participants with all three D2 biomarkers observed; n = 83) as a sensitivity analysis.

#### 2.7.4 Linear Discriminant Analysis (LDA)

To evaluate supervised phenotypic separation and quantify the discriminant contribution of each domain, LDA was applied to the four standardized domain scores (LinearDiscriminantAnalysis, scikit-learn; n_components=1). LDA scalings were computed after z-score normalization of domain scores to ensure comparability. Balanced accuracy was estimated by 5-fold stratified cross-validation (StratifiedKFold, n_splits=5, random_state=42). Results were compared with unsupervised PC1 separation using Mann-Whitney U and rank-biserial r.

#### 2.7.5 Prognostic analysis: mortality at follow-up

Vital status at follow-up (deceased vs alive) was obtained for 118 of the 163 participants from continued follow-up of the same cohort (18-24 months), carried out under the same ethics approval. The remaining 45 participants were lost to follow-up (contacted but did not respond) rather than not assessed. Because dates of death were available for only three participants, a time-to-event analysis was not feasible, and mortality was modeled as a binary outcome. Follow-up duration differed between recruitment waves and was strongly related to the outcome (23.3% mortality at 18 months vs 58.0% at 24 months; chi-square p = 0.0022). It was therefore included as a covariate in every model alongside chronological age and sex. Each baseline standardized score (CHLI and the four domains) was related to mortality by the Mann-Whitney U test and by logistic regression.

Model performance was assessed following Harrell’s recommendations for internal validation. Bootstrapping with 1000 replications was used to estimate optimism in the c-index, the calibration slope and intercept, and the Brier score; the full modeling procedure was repeated within each replication. Calibration was additionally displayed as a flexible loess curve with a bootstrap confidence band, and clinical usefulness was assessed by decision curve analysis. Minimum sample size was evaluated against both the conventional events-per-variable rule and the criterion of Riley and colleagues, which targets an expected shrinkage of no more than 10%. Analyses were conducted in Python 3.11 (statsmodels, scikit-learn), and the reporting follows the TRIPOD+AI statement.

This analysis is exploratory. It is reported as evidence of convergent validity for the index rather than as the development of a prediction model and is interpreted in that light throughout.

### 2.8 Output and reproducibility

All CHLI-derived variables were compiled, comprising: CHLI_equal (continuous score), CHLI_pca2 (data-driven continuous score), phenotype_CHLI (trichotomous), phenotype_CHLI_bin (0/1), phenotype_CHLI_label (’Healthy’/’Non-Healthy’), and the four individual domain scores (D1_functional, D2_biological, D3_cognitive_psychological, D4_metabolic_nutritional). This file serves as the primary phenotypic metadata file for all downstream analyses in the project.

### 2.9 Tool implementation and availability

To allow the index to be constructed in other cohorts with the same rules, the pipeline described in Sections 2.5 and 2.6 was reimplemented as an open-source instrument with three components that share a single method: a Python package (chli), a web calculator and a guided tour. The package reads a table of participants and a configuration file that assigns each variable to a domain and declares its direction. It returns the domain scores, CHLI_equal, CHLI_pca2, the two phenotypic labels and a report with the reliability statistics of each domain. The web calculator, available in Spanish and English, applies the same method in the browser through a step-by-step interface; the data are processed on the user’s computer and are not uploaded to a server. The guided tour explains, step by step, how the index is built and how its results should be read. The calculator and the tour are available at https://jviviana04-coder.github.io/chli-index/, and the code at https://github.com/jviviana04-coder/chli-index; version 1.0.0, used in this study, is archived in Zenodo (https://doi.org/10.5281/zenodo.24693357).

The tool makes explicit several rules that an interactive analysis leaves implicit. Cells that cannot be read as numbers are reported to the user rather than guessed, variables with fewer than three observed values or without variation are excluded with a warning, and the cut-point rule described in Section 2.6.5 is applied. Automated tests verify that the package reproduces the estimates reported in this article from the original dataset (Cronbach’s alpha and its bootstrap confidence intervals, omega, the variance explained by PC1 in each domain, the second-level loadings, the variables removed by the reliability screening and the phenotypic group sizes), and that the web calculator and the package return identical results. Supplementary Methods S1 describe the implementation, and Supplementary Table S5 shows that the package reproduces all 90 estimates reported in the text and tables of this article. A large language model (Claude, Anthropic) assisted with code development and testing of the tool, with the structured literature search and with the coding of Supplementary Table S4; all methodological decisions were made and verified by the authors. The tool is distributed under the MIT license (see Data Availability).

## 3. Results

### 3.1 Intra-domain PCA: explained variance and loadings

Intra-domain PCA was applied to the three reflective domains, all of which met the 20% variance threshold (Table S2; Fig. 2). D1 showed the highest PC1 explained variance (61.6%), which reflects the high internal coherence among the six physical function scales. This is an expected result, given that these instruments measure closely related physical performance constructs. D3 and D4 showed lower values (45.3% and 37.7%, respectively), consistent with the greater conceptual heterogeneity of their constituent variables. Both figures are higher than those obtained before the reliability screening (37.6% and 24.3%), which is the expected consequence of removing items that shared little variance with their domain. These percentages are not additive across domains. Each value represents the proportion of variance explained by PC1 within its own domain, derived from a separate PCA, and reflects internal coherence rather than a partition of a common variance pool.

**Fig. 2.**
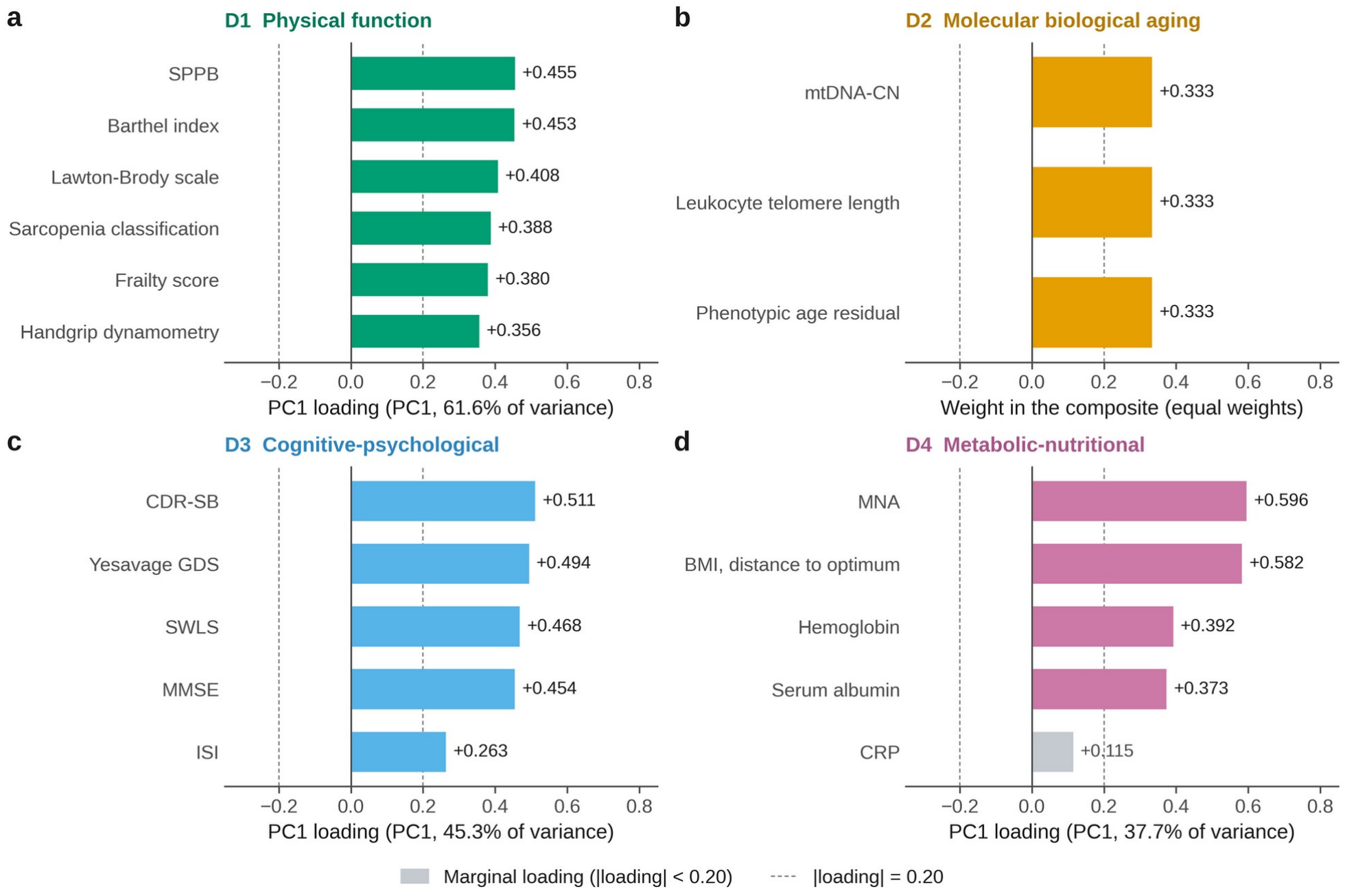
Variable weights per CHLI domain. Four-panel horizontal bar chart. For the three reflective domains (D1, D3 and D4) the bars give the loading of each retained variable on the first principal component of its own domain, and the axis label gives the PC1 explained variance. D2 is a formative composite and is not aggregated by PCA (Section 2.6.3), so its three markers enter the domain score with equal weight (0.333 each). Bars take the color of their domain, grey marks loadings below the 0.20 reference line (dashed lines), and the value of each loading is printed next to its bar. The four variables removed by the reliability screening of Section 2.5.1 are not shown

D2 was not aggregated by PCA, for the reasons given in Sections 2.5.1 and 2.6.3. Its three biomarkers show almost no shared variance: on complete cases (n = 83), the Pearson correlation between mtDNA-CN and telomere length is 0.298, and the phenotypic age residual, oriented as it enters the index, correlates −0.067 with the former and −0.065 with the latter. A principal component fitted to this structure distributes variance almost evenly across its three axes (42.0%, 30.2%, 27.8%), which is the signature of three independent variables rather than of a latent dimension. The divergence of the phenotypic age residual from the two structural biomarkers is biologically plausible, since clinical-chemistry clocks and structural cellular markers capture overlapping but distinct aspects of biological aging. That divergence may be accentuated in extreme longevity, where heterogeneity in aging trajectories is maximal.

The reliability screening removed four variables from the domain scores. In D3, GAI-SF had a corrected item-total correlation of 0.087, which indicates limited shared variance with the other cognitive-psychological instruments in this cohort. In D4, vitamin D (0.139), vitamin B12 (−0.064) and creatinine (−0.042) behaved likewise, the last two in the opposite direction to their own domain. Metabolic-nutritional heterogeneity in centenarians is therefore not well captured by a single underlying axis built from all eight candidate variables, which is consistent with the reported multifactorial nature of nutritional status in extreme old age. Removing these four variables raised alpha from 0.691 to 0.768 in D3 and from 0.471 to 0.625 in D4. The index itself was almost unchanged (Spearman rho = 0.999 between the two versions of CHLI_equal; 157 of 163 participants, 96.3%, kept the same median-split label).

### 3.2 Inter-domain correlation structure and the molecular biological domain

The Spearman correlation matrix among the four standardized domain scores shows a clear asymmetry (Table 2; Fig. 3). Domains D1, D3 and D4 are moderately intercorrelated (rho 0.359 to 0.612, all p < 10-5), whereas D2 is associated only weakly with each of them (D2-D1 = 0.089, D2-D3 = 0.031, D2-D4 = 0.084). The composite score of a domain whose internal consistency is near zero cannot correlate strongly with anything. This comparison was therefore repeated at the level of the individual biomarkers, where the reliability of the composite is not at stake. None of the nine marker-by-domain associations reached a magnitude above |rho| = 0.180, and eight of the nine had bootstrap confidence intervals including zero. After Benjamini-Hochberg correction across the nine tests, none remained significant (smallest q = 0.178). The molecular biomarkers measured here are therefore not detectably associated with functional, cognitive or metabolic-nutritional status in this cohort. The confidence intervals extend to about +/-0.37, so the data are also compatible with modest true associations, and the stronger claim of independence is not warranted.

**Fig. 3.**
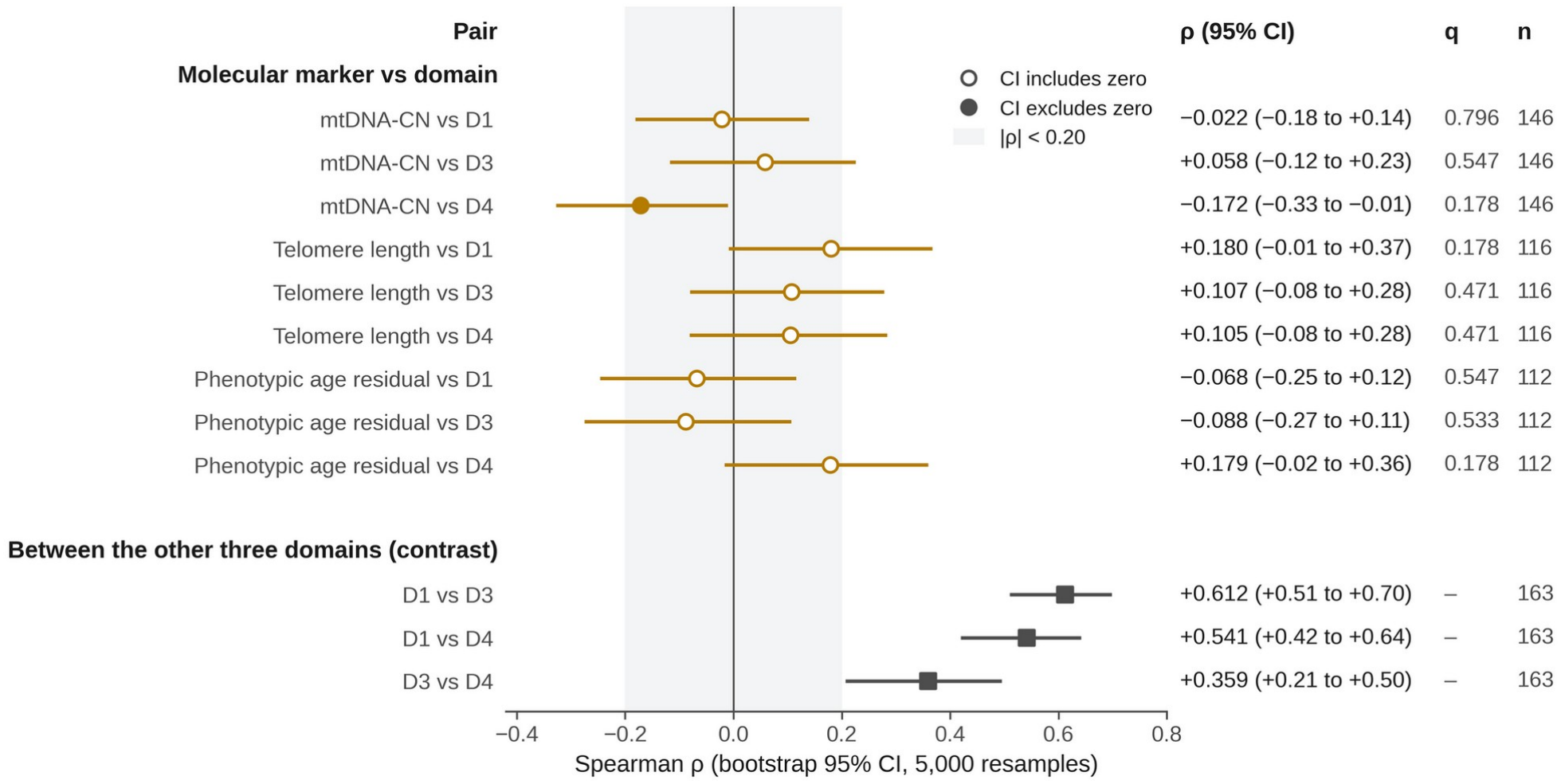
Molecular biomarkers against the other domains. Spearman correlations of mtDNA-CN, leukocyte telomere length and the phenotypic age residual with D1, D3 and D4, with bootstrap 95% confidence intervals (5000 replications). Circles mark the molecular marker–domain pairs and grey squares the contrast pairs; hollow markers indicate intervals that include zero, and the shaded band marks |ρ| < 0.20. The columns at right give ρ with its 95% confidence interval; q, Benjamini–Hochberg false discovery rate-adjusted p value; n, complete pairs. For contrast, the three correlations among D1, D3 and D4 are shown below. Reading the comparison marker by marker avoids the attenuation that affects any composite with low internal consistency

**Table 2.** Spearman correlation matrix among the four CHLI domain scores (N = 163). D2 was aggregated as a formative composite (mean of standardized biomarkers); see Section 2.6.3. Marker-level associations, which do not depend on the internal consistency of D2, are reported in Section 3.2.

| **Domain pair** | **Spearman ρ (n = 163)** | **Interpretation** |
|---|---|---|
| D1 Physical function – D2 Molecular biological aging | 0.089 | Least redundant domain |
| D1 Physical function – D3 Cognitive-psychological | 0.612 | Shared functional-cognitive axis |
| D1 Physical function – D4 Metabolic-nutritional | 0.541 | Shared functional-metabolic axis |
| D2 Molecular biological aging – D3 Cognitive-psychological | 0.031 | Least redundant domain |
| D2 Molecular biological aging – D4 Metabolic-nutritional | 0.084 | Least redundant domain |
| D3 Cognitive-psychological – D4 Metabolic-nutritional | 0.359 | Shared cognitive-metabolic axis |

The second-level PCA loading structure reproduces the same pattern (Fig. S2). PC1 (51.0% of inter-domain variance) is driven by D1 (loading = 0.602), D3 (0.559) and D4 (0.552), with D2 contributing little (0.143). D2 instead dominates the second axis. Read together with the reliability results, this structure should be interpreted as a measurement property of the index rather than as direct evidence about the biology. D2 occupies its own axis in part because its constituents do not covary with one another, and the marker-level analysis above is the more informative test.

### 3.3 CHLI distribution and version agreement

CHLI_equal showed an approximately symmetric distribution (mean = 0.000, SD = 0.688; range: −2.711 to 1.918; median = 0.000). CHLI_pca2 explained 51.0% of total inter-domain variance. The Spearman correlation between CHLI_equal and CHLI_pca2 was ρ = 0.955 (p = 4.8 × 10⁻⁸⁷), which confirms high operational equivalence between the two versions. The distribution across tertile categories was equitable: Healthy (N=55, 33.7%), Intermediate (N=53, 32.5%), and Non-Healthy (N=55, 33.7%). As illustrated in Fig. 4, the median-based binary classification identified 82 individuals (50.3%) as Healthy and 81 individuals (49.7%) as Non-Healthy.

**Fig. 4.**
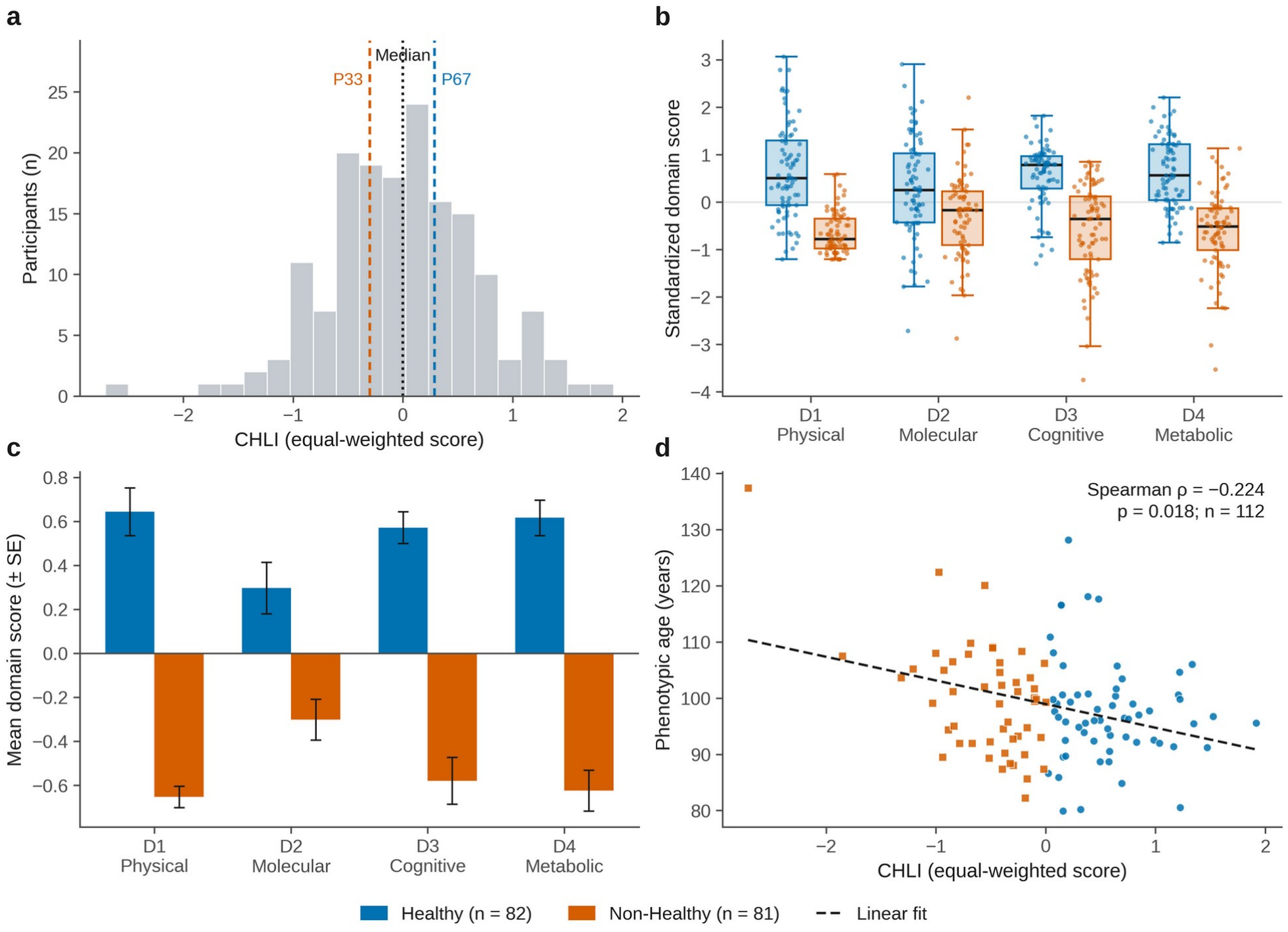
CHLI distribution and phenotypic group comparison. (a) Histogram of CHLI_equal, with dashed lines at the tertile cut-points (P33 = −0.300, P67 = 0.289) and a dotted line at the median. (b) Boxplot with overlaid strip plot of the individual domain scores by phenotypic group (Healthy, n = 82; Non-Healthy, n = 81). (c) Grouped bar chart of the mean standardized domain score per group, with standard errors. (d) Scatter of CHLI_equal against raw phenotypic age with a linear fit, colored by the binary phenotype; higher CHLI scores are associated with lower phenotypic age (Spearman ρ = −0.224, p = 0.018, n = 112)

### 3.4 Convergent validity of the CHLI

#### 3.4.1 Physiological robustness: the blood-pressure paradox

Among clinical variables not used in the index, blood pressure showed the clearest association with the CHLI (Fig. 5). Systolic blood pressure correlated positively with CHLI_equal (Spearman ρ = +0.33; n = 162; FDR < 0.001) and was higher in the Healthy than in the Non-Healthy phenotype (median 137.5 vs 122 mmHg; FDR = 0.006). Diastolic pressure showed a weaker association in the same direction (ρ = +0.22; FDR = 0.019), although the corresponding group comparison did not survive correction (FDR = 0.103). This reproduces the well-documented inverse relationship between blood pressure and mortality in the oldest-old, in which higher blood pressure marks preserved physiological robustness and is moderated by functional status [48, 49]. It indicates that the CHLI captures the robustness dimension of healthy longevity, consistent with the predominance of functional, cognitive, and nutritional information in the composite.

**Fig. 5.**
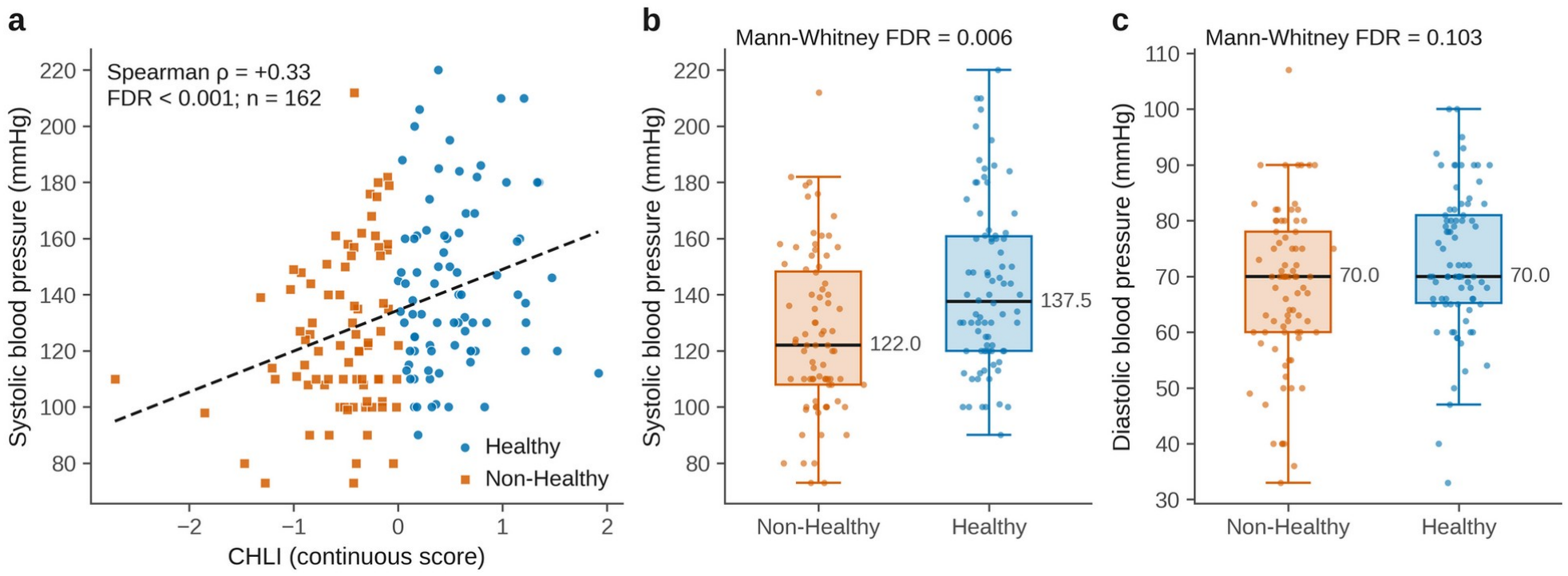
Convergent validity of the CHLI with blood pressure: the oldest-old blood-pressure paradox. (a) Scatterplot of the continuous CHLI score (CHLI_equal, x-axis) versus systolic blood pressure (y-axis); each point is one participant, colored by the median-based binary phenotype (Healthy, blue circles; Non-Healthy, orange squares), and the dashed line is the ordinary least-squares fit. Spearman ρ, the Benjamini-Hochberg FDR-corrected p value and the sample size are annotated (ρ = +0.33, FDR < 0.001, n = 162). (b) Systolic and (c) diastolic blood pressure by phenotype (box, median and interquartile range; whiskers, 1.5 × IQR; points, individual participants); the FDR-corrected Mann-Whitney U p value is shown and group medians are labeled. The systolic comparison survives correction (FDR = 0.006) and the diastolic one does not (FDR = 0.103). Higher blood pressure in the Healthy phenotype reproduces the documented inverse blood pressure–mortality association in the oldest-old. Abbreviations: CHLI, Centenarians Healthy Longevity Index; CHLI_equal, equal-weight continuous CHLI score; SBP, systolic blood pressure; DBP, diastolic blood pressure; mmHg, millimeters of mercury; ρ, Spearman rank correlation coefficient; FDR, false discovery rate (Benjamini-Hochberg); MWU, Mann-Whitney U (test); IQR, interquartile range; n, number of participants

#### 3.4.2 The CHLI is not a proxy for systemic inflammation

In contrast, independent circulating inflammatory and metabolic markers, including IL-6, ferritin, total cholesterol, hepatic enzymes, TSH, and HbA1c, were not detectably associated with the CHLI after FDR correction (Table S1). Statistical power was limited: with the available sample sizes (n = 114–142), the analysis had 80% power to detect only moderate correlations (minimum detectable |ρ| ≈ 0.23– 0.33 after correction), so weak associations cannot be excluded, and the 95% confidence intervals for the observed coefficients are correspondingly wide (IL-6 ρ = −0.06 [−0.24, +0.13]; ferritin ρ = −0.06 [−0.22, +0.11]). TNF-α showed a nominal positive association (ρ = +0.25 [+0.07, +0.41]); because the zero-inflation handling was not pre-specified across the full panel, this signal is reported without post-hoc filtering. Thus, the CHLI is not detectably a proxy for systemic inflammation and primarily characterizes functional-cognitive-nutritional health, consistent with the limited redundancy of the biological aging domain (Section 3.2).

#### 3.4.3 Exploratory immune correlates of the biological aging domain

To probe whether the biological aging domain (D2) relates to immune-inflammatory status, its constituents were tested against a panel of circulating cytokines and autoantibodies not included in the CHLI (Table S1). Phenotypic age correlated positively with interleukin-6 (IL-6; ρ = +0.35; n = 81; FDR = 0.036), an association that persisted after adjustment for sex and chronological age (partial ρ = +0.36; p = 0.001); detectable interleukin-4 was likewise associated with higher phenotypic age (FDR = 0.043). By contrast, mtDNA-CN showed positive associations with pro-inflammatory markers in the direction opposite to a simple inflammaging model (TNF, IL-8, IL-1β; FDR < 0.05), and telomere length was unrelated to any cytokine, associating only with anti–PM-Scl positivity (shorter telomeres; FDR = 0.019). No immune marker was associated with the composite D2 score after correction.

#### 3.4.4 Known-groups validity against independent clinical status

The CHLI classification, although defined statistically, corresponded to clinically meaningful differences in health. Higher continuous CHLI scores were associated with better self-perceived health (Spearman ρ = −0.45; n = 155; p < 0.001), an indicator independent of the index. The median-based Healthy phenotype also reported better self-perceived health than the Non-Healthy phenotype (median 2 vs 3; p < 0.001). The number of recorded chronic conditions behaved differently. Higher CHLI scores went with slightly more recorded diagnoses rather than fewer (ρ = +0.16; n = 163; p = 0.043; mean 1.38 vs 1.00 diagnoses by phenotype). This may reflect ascertainment rather than health. Sixty participants (36.8%) had no chronic condition recorded, and the centenarians who remain functionally and cognitively able are also those who attend medical consultations and accumulate diagnoses. Disease counts in this cohort are therefore not used as evidence of convergent validity. Two further indicators that share physical-performance inputs with domain D1, namely Fried frailty status and sarcopenia classification, showed stronger associations in the expected direction (ρ = −0.50 and −0.57, respectively; both p < 0.001) and are reported as supportive rather than independent. The convergent gradient in self-perceived health indicates that the CHLI phenotype reflects clinically recognizable variation in health status rather than a purely statistical partition.

### 3.5 Supervised recovery of the phenotypic label: an internal consistency check

As expected from the way the phenotypic label is defined, a supervised linear discriminant analysis (LDA) on the four domain scores recovers the label almost perfectly. The label is a median split on CHLI_equal, itself the mean of the four standardized domain scores, so the classifier is asked to recover a linear combination of its own predictors. The 5-fold cross-validated balanced accuracy was 0.957 ± 0.032, with near-equal standardized discriminant coefficients (D4 = 0.661, D1 = 0.649, D3 = 0.509, D2 = 0.454; range 0.45–0.66). This is an internal consistency check of the label construction, not evidence of phenotypic separation.

To confirm that this pattern reflects construction rather than signal, we applied the identical procedure to 200 simulated cohorts of pure Gaussian noise (n = 163; D1, D3 and D4 intercorrelated and D2 orthogonal by construction). The simulation reproduced the same balanced accuracy (mean 0.956; range 0.92–0.99) and near-equal coefficients across all four domains, including the orthogonal one. Any apparent contrast between D2’s small PCA loading and its LDA coefficient therefore carries no empirical content: every domain receives comparable weight because each is one quarter of the score that defines the label.

Accordingly, this supervised analysis is reported only as a diagnostic of label construction, and the corresponding figure is provided as Fig. S4. The evidence that molecular biological aging occupies a dimension distinct from functional, cognitive and metabolic status rests on the partial inter-domain limited redundancy (Section 3.2) and on the convergent blood-pressure result (Section 3.4.1), not on this classifier.

### 3.6 Sensitivity analysis: CHLI without the biological domain

The geometric structure of the four CHLI domains in principal component space is illustrated in Supplementary Figs. S1–S3. Fig. S1 shows the inter-domain PCA scatter plot (PC1 vs PC2) colored by CHLI trichotomous phenotype and by the continuous CHLI score. PC1 (51.0%) separates Healthy and Non-Healthy groups along the main healthy-longevity axis, while PC2 (24.5%) captures almost exclusively D2 variance (loading = +0.986). Fig. S2 presents the biplot of the second-level PCA, showing domain loading vectors superimposed on subject scores and the projection of D2 predominantly onto PC2 rather than PC1. Fig. S3 shows the intra-domain PCA structure (PC1 vs PC2) within each of the four domains separately, illustrating how the CHLI phenotypic groups distribute across each domain’s principal component space; the panel for D2 is descriptive, since that domain is not aggregated by PCA. Read together, these supplementary figures provide the geometric basis for the statistical findings reported in Sections 3.2 and 3.5.

Exclusion of D2 did not meaningfully alter the D1, D3 or D4 PC1 solutions. The three-domain index correlated closely with the full index (Spearman rho = 0.921) and remained essentially unrelated to D2 itself (rho = 0.079). The covarying axis of the index is therefore defined by D1, D3 and D4, with D2 adding a largely separate component. Given the measurement properties of D2 reported in Section 2.5.1, this separation reflects both the structure of the data and the limited internal consistency of the domain. It should not be read as a biological result on its own.

### 3.7 Prognostic validity: baseline CHLI and mortality at follow-up

Vital status at follow-up was available for 118 participants (58 deceased, 60 alive). The 45 without status were lost to follow-up rather than un-assessed, and chronological age did not differ between the deceased and surviving groups (median 101 vs 101.5 years). Follow-up duration was itself strongly associated with the outcome (OR 4.08 for 24 vs 18 months, p = 0.007) and is adjusted for in all models reported below. Higher baseline CHLI was associated with survival. Each standard-deviation increase corresponded to a reduction in the odds of death (OR 0.38, 95% CI 0.23 to 0.65, p = 0.0004, adjusted for age, sex and follow-up duration). Chronological age did not predict mortality within this centenarian range (OR 1.02 per year, p = 0.715). In single-domain models, physical function (D1: OR 0.40, 95% CI 0.24 to 0.66, p = 0.0004) and metabolic-nutritional status (D4: OR 0.47, 0.29 to 0.76, p = 0.0021) were associated with mortality. Cognitive-psychological status (D3: OR 0.71, 0.47 to 1.06, p = 0.094) and molecular biological aging (D2: OR 0.75, 0.51 to 1.10, p = 0.142) were not (Table 3; Fig. 6).

**Fig. 6.**
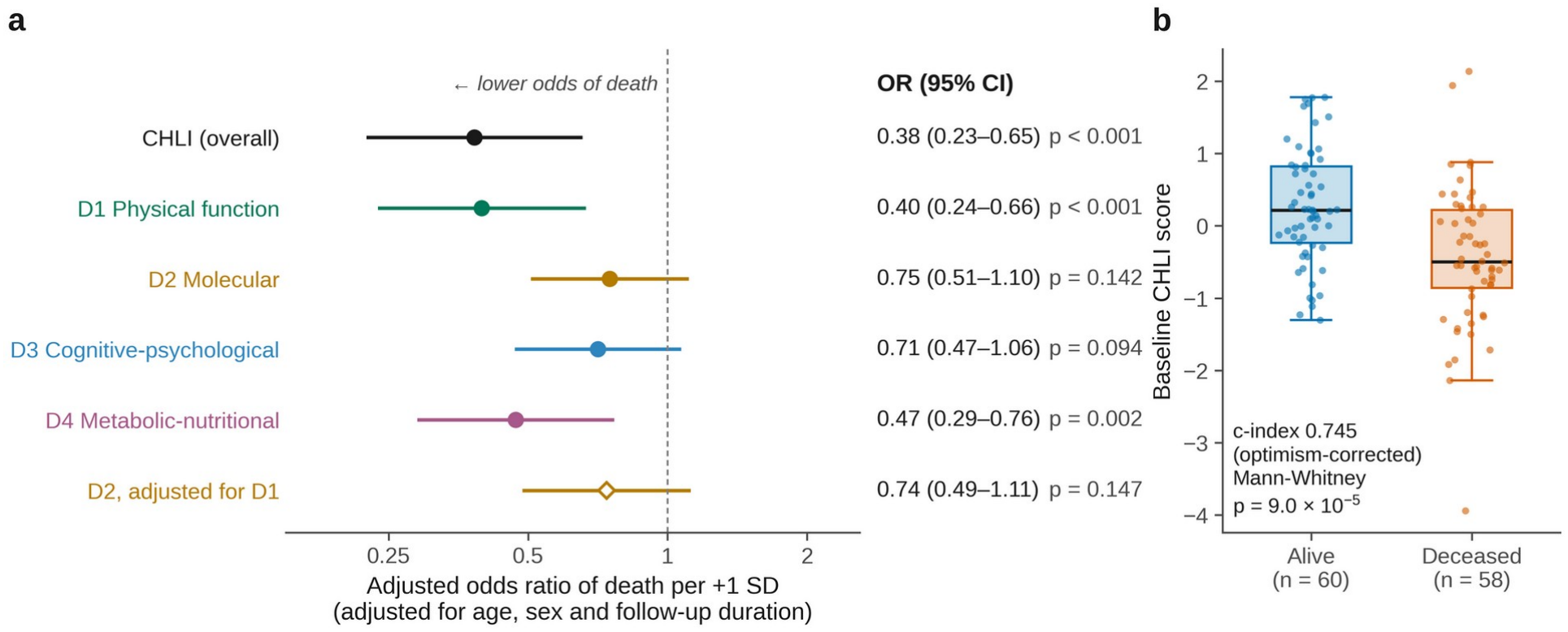
Baseline CHLI and mortality at follow-up (exploratory analysis). (a) Adjusted odds ratios of death per +1 SD for the CHLI and for each domain (logistic regression adjusted for chronological age, sex and follow-up duration; whiskers, 95% CI; dashed line, OR = 1; the odds ratio with its 95% CI and the p value are listed at right); each domain is drawn in its own color and the D2-given-D1 model with a hollow diamond. Neither D2 estimate reaches significance once follow-up duration is accounted for (Section 3.7). (b) Baseline CHLI by follow-up vital status; box, median and interquartile range; points, individual participants; the optimism-corrected c-index and the Mann-Whitney p value are annotated. n = 118 (58 deaths, 60 alive); the 45 without vital status were lost to follow-up (non-response). Chronological age was not predictive (OR 1.02 per year, p = 0.715). The outcome is binary because dates of death were unavailable

**Table 3.** Associations with mortality at follow-up (exploratory). Odds ratios are per +1 SD of the baseline score, adjusted for chronological age, sex and follow-up duration. Comparative internal validation of each model, with apparent and optimism-corrected discrimination, is reported in Supplementary Table S3. This analysis is reported as evidence of convergent validity, not as the development of a prediction model.

| **Baseline score** | **Median (deceased / alive)** | **Adjusted OR (95% CI)** | **p** |
|---|---|---|---|
| CHLI | -0.50 / +0.21 | 0.38 (0.23–0.65) | 0.0004 |
| D1 Physical function | -0.67 / -0.07 | 0.40 (0.24–0.66) | 0.0004 |
| D2 Molecular biological aging | -0.16 / +0.14 | 0.75 (0.51–1.10) | 0.1419 |
| D3 Cognitive-psychological | +0.06 / +0.44 | 0.71 (0.47–1.06) | 0.0944 |
| D4 Metabolic-nutritional | -0.44 / +0.09 | 0.47 (0.29–0.76) | 0.0021 |
| D2 given D1 (joint model) | - | 0.74 (0.49–1.11) | 0.147 |

An earlier version of this analysis, which did not adjust for follow-up duration, reported an independent association between D2 and mortality after adjustment for physical function. That association does not survive the adjustment. In the joint D1 and D2 model, D2 gives OR 0.74 (0.49 to 1.11, p = 0.147), and in the four-domain model only D1 retains significance (p = 0.017). Part of what previously appeared as a molecular signal was differential exposure time. We therefore make no claim that the molecular domain carries prognostic information beyond functional status.

Internal validation by bootstrapping (1000 replications) gave an apparent c-index of 0.771 and an optimism-corrected value of 0.745 (95% CI 0.684 to 0.852). The optimism-corrected calibration slope was 0.863 and the intercept 0.000, which indicates modest overfitting. A uniform shrinkage factor was applied accordingly, and the corrected Brier score was 0.213. Calibration was adequate across the range of predicted risk (Fig. 7a). Decision curve analysis showed net benefit over both default strategies across thresholds from 0.05 to 0.80 (Fig. 7b). The sample met the conventional events-per-variable rule (58 events for four predictors, 14.5 per variable). It fell below the minimum of approximately 150 required by the criterion of Riley and colleagues for an expected shrinkage of 10% or less, which is consistent with the calibration slope and is addressed in the Limitations.

**Fig. 7.**
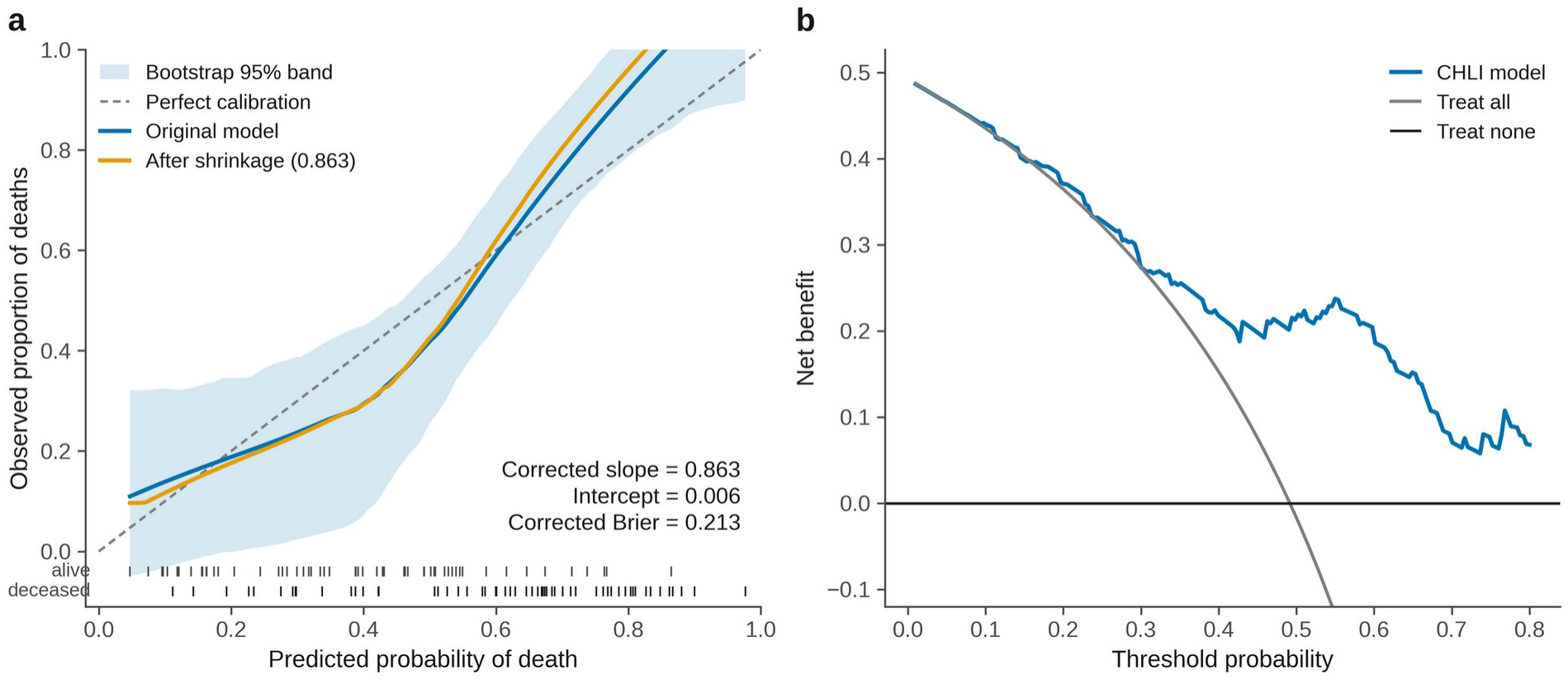
Internal validation of the prognostic model (n = 118; 58 deaths). (a) Calibration curve (loess) of the original model with a bootstrap 95% band, and the curve after uniform shrinkage; the optimism-corrected calibration slope was 0.863. (b) Decision curve analysis against the treat-all and treat-none strategies. Bootstrapping used 1000 replications

One comparison deserves to be stated explicitly. The physical function domain alone discriminates mortality as well as the full four-domain index, and the comparative internal validation of every model is given in Supplementary Table S3. The CHLI does not improve discrimination of mortality over functional measures already in routine use, and we do not present it as a prognostic instrument. Its contribution is phenotypic characterization. The index describes how a person is aging across four axes, and the association with survival reported here is evidence that the construct behaves coherently, not the purpose for which the index was built. This analysis is exploratory; the outcome is binary because dates of death were unavailable, the 45 losses to follow-up may introduce attrition bias, and the findings are hypothesis-generating and require prospective confirmation.

## 4. Discussion

The central contribution of this study is the CHLI, an open-source instrument that enables other research groups to construct the index in their own cohorts using the same rules (Section 2.9). To our knowledge, it is the first multidimensional composite index of healthy longevity developed and evaluated in a centenarian cohort to explicitly include molecular biological aging alongside functional, cognitive, and metabolic-nutritional domains. A structured, non-systematic search of PubMed, Consensus and bioRxiv/medRxiv, complemented by a general web search and conducted for this revision, identified 40 candidate studies on healthy aging indices and the multidimensional profiles of centenarians and the oldest-old. (Supplementary Table S4). Of these, 23 included centenarians and 3 of them built a multidomain composite index; none of the three included a molecular domain within the index. The closest antecedents are two. Arai and colleagues combined biomarker z-scores by biological system in Japanese centenarians, a single-domain composite in which function and cognition are outcomes rather than domains. The four-domain Successful Aging Index of Cheung and Lau, in Hong Kong near-centenarians, has no molecular component. Its construction addresses a methodological gap: conventional functional indices, although widely used in gerontological research [10, 50, 51], collapse the heterogeneity of aging into a single physical performance axis. Unlike the Frailty Index [24] or the WHO intrinsic capacity construct [9], the CHLI incorporates molecular biological aging as a separate domain. A formal head-to-head comparison against these established indices in the same cohort was beyond the present scope and is a priority for future work. Earlier work in this cohort described its health status [13], its biological age and immunosenescence [14], and the functional, cognitive, psychosocial and nutritional factors associated with depressive symptoms [15]. The CHLI differs from these studies in that it summarizes the domains, together with molecular biological aging, into a single phenotypic index instead of relating them to one outcome.

The structural observation that D2 stands apart from the other three domains requires a more careful reading than it received in earlier versions of this work. Weak correlations between a composite score and other measures can arise either because the underlying constructs differ or because the composite is unreliable. With an alpha of 0.137, the second explanation cannot be dismissed. We therefore moved the claim to the level of the individual biomarkers, where reliability of the composite is not at issue, and the result holds in a weaker form. mtDNA-CN, leukocyte telomere length and the phenotypic age residual are each only weakly related to functional, cognitive and metabolic status, and no association survived correction for multiple testing. Discordance between molecular markers and functional status in very old people has been reported before. In Italian semi-supercentenarians the frailty index showed no association with epigenetic clocks, and in the oldest-old of the SG90 cohort only one of eighteen methylation clocks tracked physical function. Our contribution is not the observation itself but its operationalization inside an index, and its first description in a Latin American cohort. One published result runs in the opposite direction and should be acknowledged: in a Danish centenarian sample, mtDNA-CN was higher in participants without physical disability.

Three further cautions apply to the molecular domain. All its markers are measured in peripheral blood, so a weak relationship with grip strength or gait speed is not surprising on biological grounds; leukocyte telomere length and muscle performance belong to different compartments. The phenotypic age residual behaves in this cohort largely as a hematological measure, correlating 0.662 with red cell distribution width, which is one of its own inputs. And no technical replicates were available, so the contribution of analytical error to the weak associations cannot be quantified. A sensitivity analysis adjusting mtDNA-CN for blood cell composition, which explained 9.8% of its variance, left the associations unchanged (D1: −0.022 crude, −0.034 adjusted). Differential cell composition therefore does not account for the pattern. The defensible statement is that blood-based molecular markers of aging show no detectable association with functional, cognitive and metabolic status in this cohort, not that molecular and functional aging are least redundant.

The behavior of phenotypic age in this cohort merits specific discussion. Higher CHLI scores went with lower phenotypic age, in the expected direction but weakly (ρ = −0.22; n = 112; p = 0.018). Phenotypic age did not separate the dichotomized CHLI groups (median 96.5 vs 99.8 years; p = 0.16). The association is therefore detectable on the continuous scale and is lost when the index is dichotomized. The Levine phenotypic age algorithm was developed and validated in the NHANES cohort [28], which primarily comprises adults aged 30–80 years [28]. Consequently, its parametric assumptions and biomarker weightings are optimized for detecting accelerated aging in mid-to-late life, rather than capturing the unique physiological status of exceptional survivors. In advanced age groups such as centenarians, traditional biological age indicators frequently suffer from a loss of calibration and predictive attenuation due to survival selection bias [52, 53]. Individuals who reach 100 years of age represent a highly filtered population whose metabolic and inflammatory profiles decouple from standard mortality risk models, which is consistent with the attenuated association observed here for a metric designed for a standard 30–80 cohort. Application of this model to centenarians involves extrapolation well beyond its calibration range, a well-recognized threat to external validity in predictive models [12]. Chronological age ≥ 100 years is systematically associated with near-complete saturation of the model’s clinical inputs (CRP, albumin, creatinine, etc.), making discrimination within the centenarian range difficult. Future work should evaluate centenarian-specific epigenetic clocks or recalibrated biological age estimators for this population. A related caveat is that the Levine phenotypic age used in D2 is itself computed in part from albumin, creatinine and C-reactive protein, which are also constituents of D4; this shared input creates a partial, non-independent overlap between the two domains that should be borne in mind when interpreting the D2–D4 relationship.

The choice of PCA over simple averaging or factor analysis for within-domain aggregation deserves methodological comment. Simple averaging implicitly assigns equal weight to all variables regardless of their variances, which can produce substantially distorted domain scores when variables have heterogeneous scales or widely different variances; a common situation in clinical datasets mixing psychometric scales, anthropometric measures, and biochemical assays [42]. PCA avoids this distortion by extracting the direction of maximum shared variance, effectively weighting each variable by its contribution to the common factor within the domain.

The biological aging constituents diverged in their immune correlates: phenotypic age tracked IL-6 in the expected inflammaging direction [54], whereas mtDNA-CN and telomere length did not. This relationship should be read cautiously, because C-reactive protein, a determinant of phenotypic age, lies downstream of IL-6, so the phenotypic age–IL-6 association is in part expected by construction. Even so, the divergence among D2 constituents reinforces that biological aging in centenarians is multidimensional and not reducible to inflammaging alone [55].

Several limitations must be acknowledged. First, the CHLI is a data-driven construct evaluated within a single cohort; external validation in an independent centenarian cohort is needed before it can be generalized. To make that validation possible, the index is released as an open-source tool that applies the same rules in any cohort (Section 2.9). Second, although an exploratory follow-up analysis linked the baseline CHLI to mortality (Section 3.7), the absence of death dates restricted this to a binary outcome and the 45 participants lost to follow-up (non-response) could introduce attrition bias; a prospective study with time-to-event data is needed to establish the CHLI’s prognostic value and to assess longitudinal functional decline. Third, median imputation introduces bias towards the median for participants with missing data; multiple imputation with multiple imputation by chained equations is planned as an additional sensitivity analysis. Fourth, D2 comprises only three variables with substantial missingness (mtDNA-CN 10%, telomere length 29%, phenotypic-age residual 31%), limiting the statistical power of biological-domain comparisons; consequently, inter-domain correlations involving D2 are attenuated by median imputation, and complete-case estimates (n = 83) are approximately twice as large and are reported alongside the primary matrix (Table 2, Section 3.2). Finally, sex was analyzed as a binary biological variable and gender identity was not recorded; because the cohort is predominantly female (71.6%), sex-stratified estimates were not sufficiently powered, and the findings may not generalize equally to men.

Three limitations specific to the prognostic analysis should also be discussed. The sample falls below the minimum of approximately 150 required by the criterion of Riley and colleagues, and the optimism-corrected calibration slope of 0.863 points in the same direction. The model is therefore presented as hypothesis-generating rather than as a validated prediction model. The index does not improve discrimination over the physical function domain alone and is not offered as a prognostic tool. Finally, survivor selection restricts the range of every variable in a centenarian cohort, which attenuates correlations for reasons of sampling rather than biology, and this applies with force to the molecular domain.

## 5. Conclusions

In Colombian centenarians, blood-based markers of molecular biological aging show no detectable association with functional, cognitive or metabolic status. The CHLI, which integrates the four aging domains through a reproducible pipeline implemented in Python, is offered as a transparent framework for phenotypic characterization. Higher baseline scores were associated with survival in an exploratory follow-up analysis, which we report as evidence that the construct behaves coherently rather than as a prognostic claim. The index does not discriminate mortality better than functional measures already in use and was not built for that purpose.

The index is available in continuous form (CHLI_equal, recommended for correlation and regression analyses) and as a balanced binary phenotypic label (Healthy/Non-Healthy, for supervised classification tasks). The full computational pipeline is openly available as a Python package and a bilingual web calculator (Section 2.9; see Data Availability). The CHLI provides a transparent and reproducible framework for multidimensional phenotyping in extreme old age and establishes a practical platform for external validation and downstream analyses in centenarian cohorts.

## Supporting information

Supplementary Methods S1 and Table S5: implementation of the CHLI tool

## Acknowledgments

We extend our special thanks to the members of the Colombian Centenarian Alliance, to Robinson Cuadros and Ivan Lozada-Martinez, for scientific discussion, the location of centenarians, and their assistance with collection of data for this project.

## Ethics approval

This study was approved by the Ethics Committee of the Universidad de la Costa (Comité de Ética, Acta No. 265, September 22, 2025) for the research project “Longevity in Colombia: A Translational Model Based on Centenarians for Healthy Aging Science”. The study was conducted in accordance with the Declaration of Helsinki. Written informed consent was obtained from all participants or their legal representatives. The same approval covers the follow-up of vital status reported in Section 3.7, which was carried out within the approved project; no separate amendment was required.

## Data availability

The datasets and analysis notebooks generated during this study are not publicly available owing to privacy and ethical restrictions related to the potential identifiability of participants in this centenarian cohort. The CHLI-derived variables and the analysis notebooks are available from the corresponding author upon reasonable request, subject to approval by the co-authors and the corresponding ethics committee. The CHLI tool (Python package, web calculator and guided tour), the configuration used in this study, a synthetic example cohort and the automated tests are openly available under the MIT license at https://github.com/jviviana04-coder/chli-index and archived in Zenodo (version 1.0.0, https://doi.org/10.5281/zenodo.24693357). The repository contains no participant data.

## Declaration of generative AI and AI-assisted technologies in the manuscript preparation process

During the preparation of this work the authors used Claude (Anthropic) to assist with code development, including the CHLI tool (Python package, web calculator and guided tour), with the structured literature search and the coding of Supplementary Table S4, and with language editing. All methodological decisions were made by the authors, and the tool was verified against the original analysis with automated tests. After using this tool, the authors reviewed and edited the content as needed and take full responsibility for the content of the publication.

## Supplementary Information

Supplementary file 1 (CHLI_vF_ESM1_Tables_S1-S3_Figs_S1-S4.pdf)

Supplementary Tables S1–S3 and Supplementary Figs. S1–S4.

Supplementary file 2 (CHLI_vF_ESM2_Table_S4.pdf): Supplementary Table S4, studies identified in a structured literature search on composite indices of healthy or successful aging and on the multidimensional characterization of centenarians and the oldest old, with its legend, coding definitions and references.

Supplementary file 3 (CHLI_vF_ESM3_Tool.pdf): Supplementary Methods S1, implementation of the CHLI tool, and Supplementary Table S5, reproduction of the published estimates by the chli package.

## Abbreviations

BMI: body mass index
CDR-SB: Clinical Dementia Rating Sum of Boxes
CHLI: Centenarians Healthy Longevity Index
CI: confidence interval
CRP: C-reactive protein
D1–D4: CHLI domains (D1: physical function
D2: molecular biological aging
D3: cognitive-psychological status
D4: metabolic-nutritional status)
EDTA: ethylenediaminetetraacetic acid
EFA: exploratory factor analysis
FDR: false discovery rate
GAI-SF: Geriatric Anxiety Inventory–Short Form
GDS: Geriatric Depression Scale
IL-6: interleukin-6
ISI: Insomnia Severity Index
LDA: linear discriminant analysis
LTL: leukocyte telomere length
LyB: Lawton-Brody scale
MMqPCR: monochrome multiplex quantitative PCR
MMSE: Mini-Mental State Examination
MNA: Mini Nutritional Assessment
mtDNA-CN: mitochondrial DNA copy number
OR: odds ratio
PC1 and PC2: first and second principal components
PCA: principal component analysis
PCR: polymerase chain reaction
SD: standard deviation
SPPB: Short Physical Performance Battery
SWLS: Satisfaction With Life Scale
WHO: World Health Organization.

## References

1. Robine JM, Cubaynes S. Worldwide demography of centenarians. Mech Ageing Dev. 2017;165(Pt B):59–67. 10.1016/j.mad.2017.03.004

2. Borras C, Ingles M, Mas-Bargues C, Dromant M, Sanz-Ros J, Román-Domínguez A, et al. Centenarians: an excellent example of resilience for successful ageing. Mech Ageing Dev. 2020;186:111199. 10.1016/j.mad.2019.111199

3. Milman S, Barzilai N. Discovering biological mechanisms of exceptional human health span and life span. Cold Spring Harb Perspect Med. 2023;13(9):a041204. 10.1101/cshperspect.a041204

4. Sebastiani P, Perls TT. The genetics of extreme longevity: lessons from the New England Centenarian Study. Front Genet. 2012;3:277. 10.3389/fgene.2012.00277

5. Bergland A, Strand BH. Norwegian reference values for the Short Physical Performance Battery (SPPB): the Tromsø Study. BMC Geriatr. 2019;19(1):216. 10.1186/s12877-019-1234-8

6. Braun T, Thiel C, Schulz RJ, Grüneberg C. Responsiveness and interpretability of commonly used outcome assessments of mobility capacity in older hospital patients with cognitive spectrum disorders. Health Qual Life Outcomes. 2021;19(1):68. 10.1186/s12955-021-01690-3

7. González N, Bilbao A, Forjaz MJ, Ayala A, Orive M, Garcia-Gutierrez S, et al. Psychometric characteristics of the Spanish version of the Barthel Index. Aging Clin Exp Res. 2018;30(5):489–97. 10.1007/s40520-017-0809-5

8. Lutomski JE, Krabbe PFM, Bleijenberg N, Blom J, Kempen GIJM, MacNeil-Vroomen J, et al. Measurement properties of the EQ-5D across four major geriatric conditions: findings from TOPICS-MDS. Health Qual Life Outcomes. 2017;15(1):45. 10.1186/s12955-017-0616-x

9. Beard JR, Si Y, Liu Z, Chenoweth L, Hanewald K. Intrinsic capacity: validation of a new WHO concept for healthy aging in a longitudinal Chinese study. J Gerontol A Biol Sci Med Sci. 2022;77(1):94–100. 10.1093/gerona/glab226

10. Cesari M, Araujo de Carvalho I, Amuthavalli Thiyagarajan J, Cooper C, Martin FC, Reginster JY, et al. Evidence for the domains supporting the construct of intrinsic capacity. J Gerontol A Biol Sci Med Sci. 2018;73(12):1653–60. 10.1093/gerona/gly011

11. Cosco TD, Prina AM, Perales J, Stephan BCM, Brayne C. Operational definitions of successful aging: a systematic review. Int Psychogeriatr. 2014;26(3):373–81. 10.1017/S1041610213002287

12. Yu Z, Lozupone M, Chen J, Bao Z, Ruan Q, Panza F. The biological rationale for integrating intrinsic capacity into frailty models. Clin Interv Aging. 2025;20:273–86. 10.2147/CIA.S509990

13. Lozada-Martinez ID, Castelblanco-Toro SM, Salazar-Uribe JC, García Rudas V, Diaz Gutiérrez MJ, Montaño Vega LD, et al. Health status characteristics and aging determinants of centenarians in Colombia: a real-life expanded cohort profile description. BMC Geriatr. 2026;26(1):451. 10.1186/s12877-026-07198-z

14. Anaya JM, Ruiz-Narváez EA, Lozada-Martinez ID, Rojas M, Monsalve DM, Álvarez-Álvarez JA, et al. Biological age and immunosenescence in Colombian centenarians. NPJ Aging. 2026;12(1):60. 10.1038/s41514-026-00340-6

15. Anaya JM, Guillen-Burgos HF, Lozada-Martinez ID, Birchenall-Jiménez CI. Multidimensional factors associated with depressive symptoms in Colombian centenarians. Am J Geriatr Psychiatry. 2026;34(12):1521–32. 10.1016/j.jagp.2026.07.009

16. Lahiri DK, Nurnberger JI Jr. A rapid non-enzymatic method for the preparation of HMW DNA from blood for RFLP studies. Nucleic Acids Res. 1991;19(19):5444. 10.1093/nar/19.19.5444

17. Cawthon RM. Telomere length measurement by a novel monochrome multiplex quantitative PCR method. Nucleic Acids Res. 2009;37(3):e21. 10.1093/nar/gkn1027

18. Livak KJ, Schmittgen TD. Analysis of relative gene expression data using real-time quantitative PCR and the 2(-Delta Delta C(T)) method. Methods. 2001;25(4):402–8. 10.1006/meth.2001.1262

19. Mahoney FI, Barthel DW. Functional evaluation: the Barthel Index. Md State Med J. 1965;14:61–5.

20. Lawton MP, Brody EM. Assessment of older people: self-maintaining and instrumental activities of daily living. Gerontologist. 1969;9(3):179–86.

21. Wei L, Hodgson C. Clinimetrics: the Lawton-Brody Instrumental Activities of Daily Living Scale. J Physiother. 2023;69(1):57. 10.1016/j.jphys.2022.06.007

22. Welch SA, Ward RE, Beauchamp MK, Leveille SG, Travison T, Bean JF. The Short Physical Performance Battery (SPPB): a quick and useful tool for fall risk stratification among older primary care patients. J Am Med Dir Assoc. 2021;22(8):1646–51. 10.1016/j.jamda.2020.09.038

23. Bohannon RW. Test-retest reliability of measurements of hand-grip strength obtained by dynamometry from older adults: a systematic review of research in the PubMed database. J Frailty Aging. 2017;6(2):83–7. 10.14283/jfa.2017.8

24. Kojima G, Iliffe S, Walters K. Frailty index as a predictor of mortality: a systematic review and meta-analysis. Age Ageing. 2018;47(2):193–200. 10.1093/ageing/afx162

25. Cruz-Jentoft AJ, Bahat G, Bauer J, Boirie Y, Bruyère O, Cederholm T, et al. Sarcopenia: revised European consensus on definition and diagnosis. Age Ageing. 2019;48(1):16–31. 10.1093/ageing/afy169

26. Sekiya FS, da Silva CPN, Oba-Shinjo SM, Santos-Bezerra DP, Ravagnani FG, Pasqualucci CA, et al. Identification of two patterns of mitochondrial DNA-copy number variation in postcentral gyrus during aging, influenced by body mass index and type 2 diabetes. Exp Gerontol. 2022;168:111932. 10.1016/j.exger.2022.111932

27. Daios S, Anogeianaki A, Kaiafa G, Kontana A, Veneti S, Gogou C, et al. Telomere length as a marker of biological aging: a critical review of recent literature. Curr Med Chem. 2022;29(34):5478–95. 10.2174/0929867329666220713123750

28. Levine ME, Lu AT, Quach A, Chen BH, Assimes TL, Bandinelli S, et al. An epigenetic biomarker of aging for lifespan and healthspan. Aging (Albany NY). 2018;10(4):573–91. 10.18632/aging.101414

29. Folstein MF, Folstein SE, McHugh PR. “Mini-mental state”. A practical method for grading the cognitive state of patients for the clinician. J Psychiatr Res. 1975;12(3):189–98. 10.1016/0022-3956(75)90026-6

30. O’Bryant SE, Waring SC, Cullum CM, Hall J, Lacritz L, Massman PJ, et al. Staging dementia using Clinical Dementia Rating Scale Sum of Boxes scores: a Texas Alzheimer’s research consortium study. Arch Neurol. 2008;65(8):1091–5. 10.1001/archneur.65.8.1091

31. Yesavage JA, Brink TL, Rose TL, Lum O, Huang V, Adey M, et al. Development and validation of a geriatric depression screening scale: a preliminary report. J Psychiatr Res. 1982;17(1):37–49. 10.1016/0022-3956(82)90033-4

32. Diener E, Emmons RA, Larsen RJ, Griffin S. The Satisfaction With Life Scale. J Pers Assess. 1985;49(1):71–5. 10.1207/s15327752jpa4901_13

33. Bastien CH, Vallières A, Morin CM. Validation of the Insomnia Severity Index as an outcome measure for insomnia research. Sleep Med. 2001;2(4):297–307. 10.1016/s1389-9457(00)00065-4

34. Pachana NA, Byrne GJ, Siddle H, Koloski N, Harley E, Arnold E. Development and validation of the Geriatric Anxiety Inventory. Int Psychogeriatr. 2007;19(1):103–14. 10.1017/S1041610206003504

35. Guigoz Y. The Mini Nutritional Assessment (MNA) review of the literature: what does it tell us? J Nutr Health Aging. 2006;10(6):466–85.

36. Tomasiewicz A, Polański J, Tański W. Advancing the understanding of malnutrition in the elderly population: current insights and future directions. Nutrients. 2024;16(15):2502. 10.3390/nu16152502

37. Van Rossum G, Drake FL. Python 3 reference manual. Scotts Valley (CA): CreateSpace; 2009.

38. Pedregosa F, Varoquaux G, Gramfort A, Michel V, Thirion B, Grisel O, et al. Scikit-learn: machine learning in Python. J Mach Learn Res. 2011;12:2825–30.

39. Liu S, Cao W, Li Z, Wang S, Yang S, Lu M, et al. Association between different adiposity measures and all-cause mortality risk among centenarians: a prospective cohort study. Clin Nutr. 2023;42(7):1219–26. 10.1016/j.clnu.2023.04.023

40. Lorenzini A. How much should we weigh for a long and healthy life span? The need to reconcile caloric restriction versus longevity with body mass index versus mortality data. Front Endocrinol (Lausanne). 2014;5:121. 10.3389/fendo.2014.00121

41. Sterne JAC, White IR, Carlin JB, Spratt M, Royston P, Kenward MG, et al. Multiple imputation for missing data in epidemiological and clinical research: potential and pitfalls. BMJ. 2009;338:b2393. 10.1136/bmj.b2393

42. Fong S, Pabis K, Latumalea D, Dugersuren N, Unfried M, Tolwinski N, et al. Principal component-based clinical aging clocks identify signatures of healthy aging and targets for clinical intervention. Nat Aging. 2024;4(8):1137–52. 10.1038/s43587-024-00646-8

43. Hasan BMS, Abdulazeez AM. A review of principal component analysis algorithm for dimensionality reduction. J Soft Comput Data Min. 2021;2(1):20–30. 10.30880/jscdm.2021.02.01.003

44. Moreira J, Silva B, Faria H, Santos R, Sousa ASP. Systematic review on the applicability of principal component analysis for the study of movement in the older adult population. Sensors (Basel). 2023;23(1):205. 10.3390/s23010205

45. Cain MK, Zhang Z, Yuan KH. Univariate and multivariate skewness and kurtosis for measuring nonnormality: prevalence, influence and estimation. Behav Res Methods. 2017;49(5):1716–35. 10.3758/s13428-016-0814-1

46. Fagerland MW. t-tests, non-parametric tests, and large studies--a paradox of statistical practice? BMC Med Res Methodol. 2012;12:78. 10.1186/1471-2288-12-78

47. Virtanen P, Gommers R, Oliphant TE, Haberland M, Reddy T, Cournapeau D, et al. SciPy 1.0: fundamental algorithms for scientific computing in Python. Nat Methods. 2020;17(3):261–72. 10.1038/s41592-019-0686-2

48. Warmerdam M, Baris L, van Liebergen M, Ansems A, Esteve Cuevas L, Willeboer M, et al. The association between systolic blood pressure and in-hospital mortality in older emergency department patients who are hospitalised with a suspected infection. Emerg Med J. 2018;35(10):619–22. 10.1136/emermed-2018-207502

49. Weidung B, Boström G, Toots A, Nordström P, Carlberg B, Gustafson Y, et al. Blood pressure, gait speed, and mortality in very old individuals: a population-based cohort study. J Am Med Dir Assoc. 2015;16(3):208–14. 10.1016/j.jamda.2014.09.004

50. Kuchel GA, Hevener AL, Ruby JG, Sebastiani P, Kumar V. Workshop report-Heterogeneity and Successful Aging Part I: heterogeneity in aging-challenges and opportunities. J Gerontol A Biol Sci Med Sci. 2025;80(4):glaf023. 10.1093/gerona/glaf023

51. Yang Y, Li X, Gao S, Gao Y. What characterizes the exceptional cognition of superagers? A systematic review of multidomain biomarkers of successful cognitive aging. Gerontologist. 2026;66(4):gnaf277. 10.1093/geront/gnaf277

52. Monti S, Lustgarten MS, Huang Z, Song Z, Li M, Ellis D, et al. Metabolomic signatures of extreme old age: findings from the New England Centenarian Study. GeroScience. 2026. 10.1007/s11357-026-02174-2

53. Wu Y, Zhang T, Li S, Leung J, Kwok T. Utility of biological aging markers for mortality risk stratification in community-dwelling older adults: insights from the Mr. OS and Ms. OS (Hong Kong) cohort. J Gerontol A Biol Sci Med Sci. 2026;81(5):glag073. 10.1093/gerona/glag073

54. Ferrucci L, Fabbri E. Inflammageing: chronic inflammation in ageing, cardiovascular disease, and frailty. Nat Rev Cardiol. 2018;15(9):505–22. 10.1038/s41569-018-0064-2

55. Ni X, Chen T, Long Y, Li Y, Zhang Z, Long E. Centenarians: a model of immune resilience against multimorbidity. Life Med. 2025;4(6):lnaf033. 10.1093/lifemedi/lnaf033

