## Supplementary Tables S1-S3 and Supplementary Figures S1-S4 for "The Centenarians Healthy Longevity Index: A Multidimensional Framework for Phenotypic Characterization of Successful Aging"

### Supplementary file 1. Supplementary Tables S1–S3 and Supplementary Figs. S1–S4

Table S1. Convergent-validity analyses. Associations of the CHLI (Panel A) and of the biological aging domain D2 and its constituents (Panel B, exploratory) with clinical variables and immune markers not used in the index. Panel A: Spearman correlation of CHLI_equal with each variable and Mann-Whitney comparison between Healthy ($n=82$) and Non-Healthy ($n=81$) phenotypes. Panel B: continuous cytokines, Spearman on log1p values; cytokines with excess zeros, two-part model (Mann-Whitney, detectable vs undetectable); autoantibodies ($\geq 10$ positive), Mann-Whitney. $p$ two-sided; FDR, Benjamini-Hochberg within each family; partial $\rho$ adjusted for sex and chronological age. Only FDR-significant immune associations are shown in Panel B; the full panel (22 cytokines/autoantibodies) is available in the accompanying data file.

#### Panel A. CHLI convergent validity against independent clinical variables

| Variable | n | Spearman $\rho$ | p | FDR | Median (Healthy) | Median (Non-Healthy) | MWU FDR |
| --- | --- | --- | --- | --- | --- | --- | --- |
| Systolic BP | 162 | +0.327 | 2.2e-05 | 3.1e-04 | 137.5 | 122.0 | 0.006 |
| Diastolic BP | 162 | +0.224 | 0.004 | 0.019 | 70.0 | 70.0 | 0.103 |
| IL-6 | 114 | -0.057 | 0.550 | 0.642 | 10.1 | 11.8 | 0.739 |
| TNF-α | 114 | +0.247 | 0.008 | 0.028 | 0.94 | 0.05 | 0.161 |
| Ferritin | 142 | -0.059 | 0.483 | 0.642 | 139.8 | 151.5 | 0.341 |
| Neutrophils | 148 | -0.089 | 0.281 | 0.438 | 58.0 | 57.7 | 0.991 |
| Total cholesterol | 143 | +0.172 | 0.040 | 0.113 | 165.0 | 155.0 | 0.161 |
| HbA1c | 80 | +0.143 | 0.206 | 0.360 | 5.8 | 5.5 | 0.012 |
| TSH | 142 | +0.113 | 0.182 | 0.360 | 3.2 | 2.1 | 0.161 |
| AST | 144 | -0.012 | 0.886 | 0.886 | 22.5 | 24.0 | 0.739 |
| ALT | 144 | +0.029 | 0.733 | 0.790 | 14.7 | 15.0 | 0.883 |
| GGT | 80 | +0.319 | 0.004 | 0.019 | 30.1 | 20.1 | 0.017 |
| Polypharmacy | 157 | +0.051 | 0.530 | 0.642 | 0.00 | 0.00 | 0.161 |
| Education | 155 | +0.126 | 0.118 | 0.276 | 0.00 | 0.00 | 0.118 |

### Panel B. Exploratory immune correlates of the biological aging domain (FDR-significant)

| D2 variable | Immune marker | Test | n | $\rho$ or $\Delta$median | p | FDR | Partial $\rho$ (sex, age) |
| --- | --- | --- | --- | --- | --- | --- | --- |
| Phenotypic age | IL_6 | Spearman (log1p) | 81 | +0.352 | 0.001 | 0.035 | +0.356 |
| Phenotypic age | IL_4 | Two-part (MWU) | 81 | +4.352 | 0.003 | 0.043 | , |
| mtDNA-CN | IL_8 | Spearman (log1p) | 113 | +0.282 | 0.002 | 0.038 | +0.275 |
| mtDNA-CN | IL_1b (pg/ml) | Two-part (MWU) | 113 | +99.532 | 0.004 | 0.044 | , |
| mtDNA-CN | TNF | Two-part (MWU) | 113 | +123.036 | 3.3e-04 | 0.010 | , |
| Telomere length | PM-Scl | MWU (pos vs neg) | 106 | -3.175 | 6.3e-04 | 0.019 | , |

Table S2. Intra-domain aggregation of the CHLI. For the three reflective domains (D1, D3 and D4) the table gives the PC1 explained variance and the loadings of the variables retained after the reliability screening of Section 2.5.1, sorted by absolute magnitude. The pre-specified quality threshold was 20%. D2 is a formative composite and is not aggregated by PCA, so its three markers enter with equal weight. Each percentage is the proportion of variance explained by PC1 within that domain only, computed from a separate PCA per domain; the values are not expected to sum to 100% across domains, since they come from three independent decompositions, each with its own total variance. A higher percentage indicates greater internal coherence among the variables of the domain. D1 (61.6%) is the most coherent, as its six physical function scales are closely correlated, and D4 (37.7%) the most heterogeneous, reflecting the diverse biological nature of its five metabolic and nutritional variables. The four variables removed by the screening (GAI-SF, vitamin D, vitamin B12 and creatinine) are listed in Table 1 and are not included here.

| Variable | PC1 loading |
| --- | --- |
| **D1 · Physical function · PC1 explained variance = 61.6%** | |
| SPPB | +0.455 |
| Barthel index | +0.453 |
| Lawton–Brody scale (LyB) | +0.408 |
| Sarcopenia classification | +0.388 |
| Frailty score | +0.380 |
| Handgrip dynamometry | +0.356 |
| **D2 · Molecular biological aging · formative composite (mean of z scores); PC1 not applicable** | |
| mtDNA-CN | equal weight (0.333) |
| Leukocyte telomere length | equal weight (0.333) |
| Phenotypic age residual | equal weight (0.333) |
| **D3 · Cognitive–psychological · PC1 explained variance = 45.3%** | |
| CDR-SB | +0.511 |
| Yesavage GDS | +0.494 |
| SWLS | +0.468 |
| MMSE | +0.454 |
| ISI | +0.263 |
| **D4 · Metabolic–nutritional · PC1 explained variance = 37.7%** | |
| MNA | +0.596 |
| BMI, distance to optimum | +0.582 |
| Hemoglobin | +0.392 |
| Serum albumin | +0.373 |
| CRP | +0.115 |

Table S3. Comparative internal validation of the prognostic models (exploratory). Each row is a separate logistic model for vital status at follow-up (n = 118, 58 events), adjusted for chronological age, sex and follow-up duration. Apparent and optimism-corrected values were obtained by bootstrapping with 1000 replications, repeating the full modeling procedure within each replication. The calibration slope and the Brier score are the optimism-corrected values. Physical function alone reaches the same corrected discrimination as the full index, which is why the CHLI is not presented as a prognostic instrument (Section 3.7).

| **Model** | **Apparent c-index** | **Corrected c-index (95% CI)** | **Calibration slope** | Brier (corrected) |
| --- | --- | --- | --- | --- |
| CHLI | 0.771 | 0.745 (0.684 to 0.852) | 0.863 | 0.213 |
| D1 Physical function | 0.774 | 0.745 (0.690 to 0.854) | 0.854 | 0.215 |
| D2 Molecular biological aging | 0.698 | 0.659 (0.590 to 0.790) | 0.787 | 0.240 |
| D3 Cognitive-psychological | 0.694 | 0.658 (0.596 to 0.781) | 0.808 | 0.238 |
| D4 Metabolic-nutritional | 0.757 | 0.728 (0.655 to 0.841) | 0.855 | 0.221 |
| D1 and D2 (joint model) | 0.783 | 0.755 (0.686 to 0.855) | 0.850 | 0.210 |
| Four domains | 0.796 | 0.750 (0.705 to 0.868) | 0.772 | 0.213 |

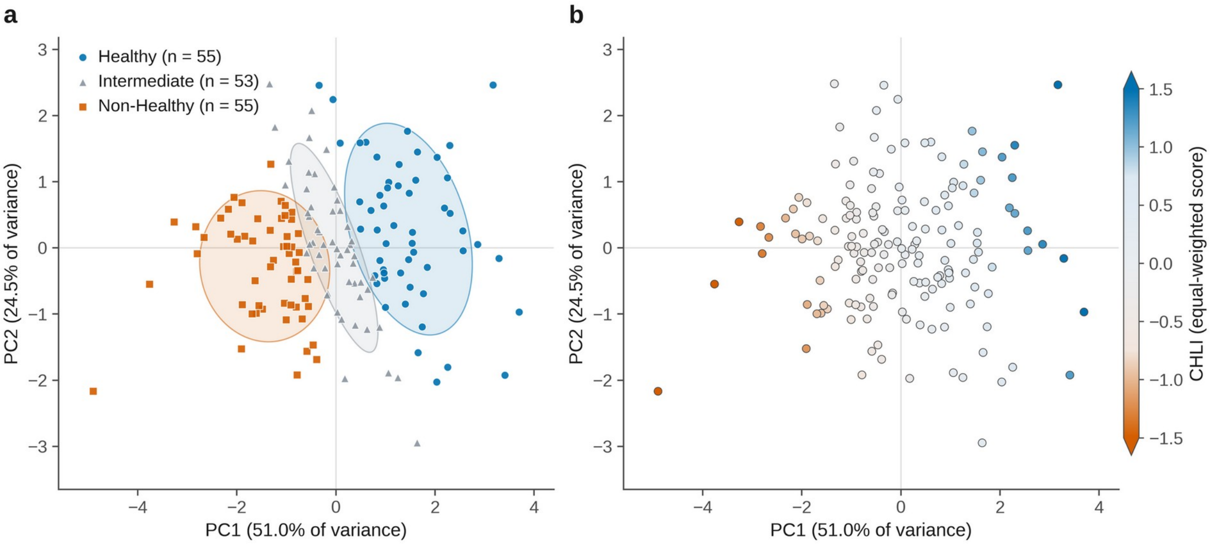


**Fig. S1** Inter-domain PCA scatter plot. Second-level PCA on the four standardized CHLI domain scores (D1 physical function, D2 molecular biological aging, D3 cognitive-psychological, D4 metabolic-nutritional; N = 163). (a) Subject scores colored by CHLI trichotomous phenotype (Healthy, Intermediate, Non-Healthy);

ellipses represent 1.5 SD covariance contours per group. (b) Same projection colored by the continuous CHLI_equal score (orange–blue gradient, truncated at ±1.5). PC1 (51.0%) represents the main healthy-longevity axis, driven by D1 (loading = +0.602), D3 (+0.559) and D4 (+0.552); D2 contributes little to this axis (+0.143 under imputation; +0.304 in complete cases, $n = 83$). PC2 (24.5%) captures almost exclusively the molecular biological aging dimension: D2 loading = +0.986, with D1 (−0.098), D3 (−0.137) and D4 (−0.011) near zero. This two-component structure shows that the molecular domain occupies an axis of its own, which Section 3.2 reads as a measurement property of the index rather than as a biological result

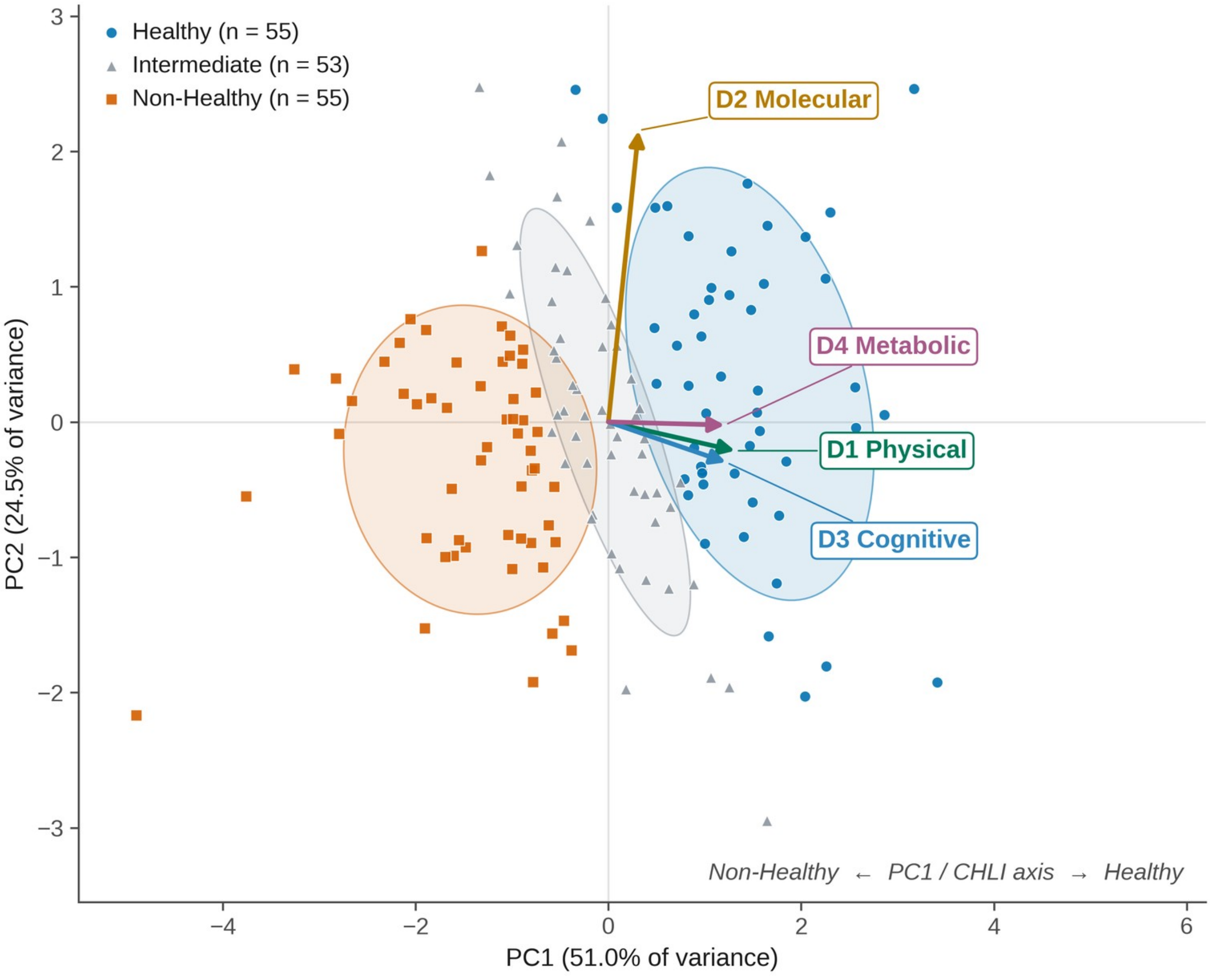


**Fig. S2** Biplot of the second-level PCA on standardized CHLI domain scores (N = 163). Points represent individual participants colored by CHLI trichotomous phenotype; ellipses represent 1.5 SD covariance contours per group. Arrows show the domain loading vectors, scaled by a single common factor for visual clarity, so that their relative lengths and their directions are informative and their absolute lengths are not. D2 (orange) projects almost entirely onto PC2 (loading = +0.986), whereas D1, D3 and D4 project onto PC1 (+0.602, +0.559 and +0.552, respectively). The annotation at the lower right indicates the direction of increasing CHLI_equal along PC1

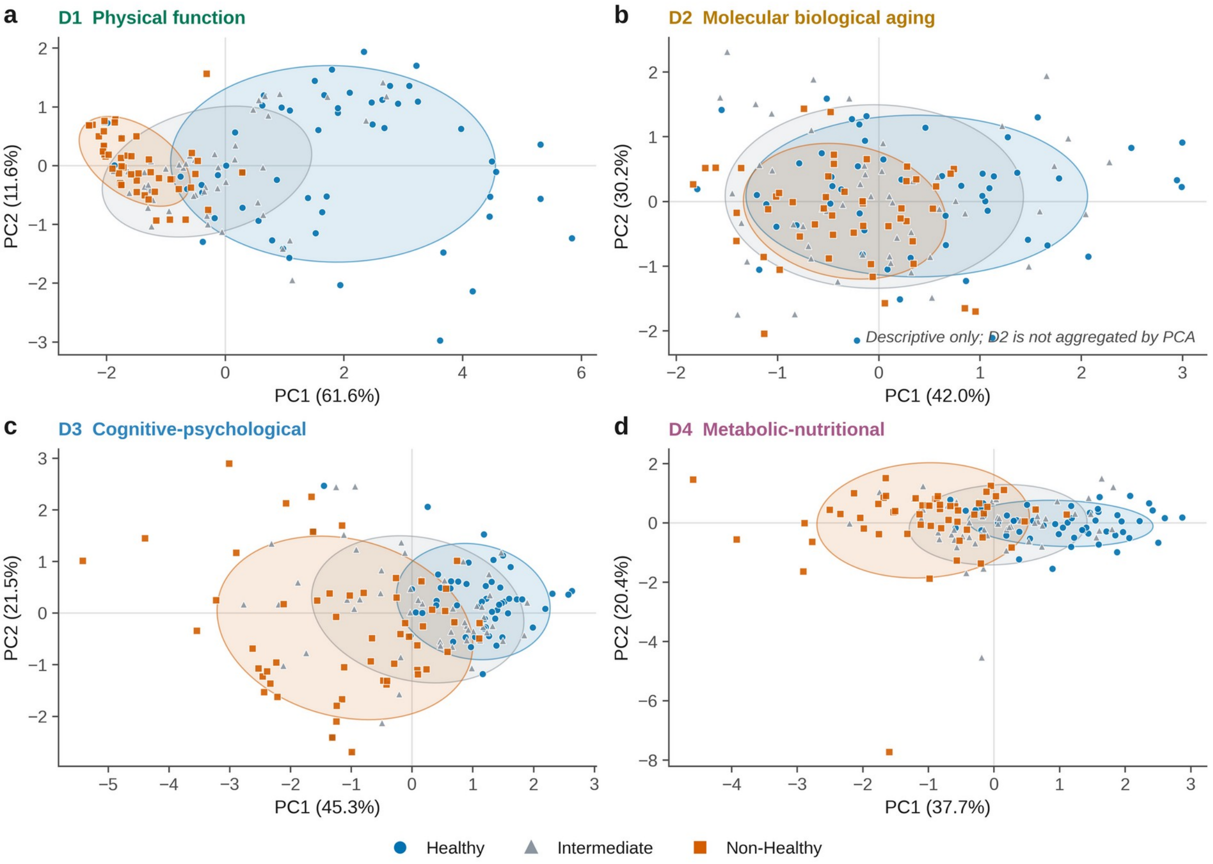


**Fig. S3** Intra-domain PCA scatter plots (PC1 vs PC2) for each of the four CHLI domains. Each PCA was computed independently on the standardized, polarity-aligned variables of the corresponding domain, after per-variable median imputation, on all 163 participants. Points represent individual participants colored by CHLI trichotomous phenotype; ellipses, 1.5 SD covariance contours per group. The axis labels give the variance explained by PC1 and PC2; the PC1 values match the values reported in Table S2 and Section 3.1 (D1 61.6%, D3 45.3%, D4 37.7%). Panel b is descriptive only: D2 is a formative composite and is not aggregated by PCA (Section 2.6.3), and the near-equal split of its variance across the three axes (42.0%, 30.2%, 27.8%) is itself the evidence that its three markers share no common dimension. Per-domain effective sample sizes before imputation were D1

= 146, D2 = 83, D3 = 129 and D4 = 115. For D1, D3 and D4, PC1 is the domain score used in the construction of the CHLI

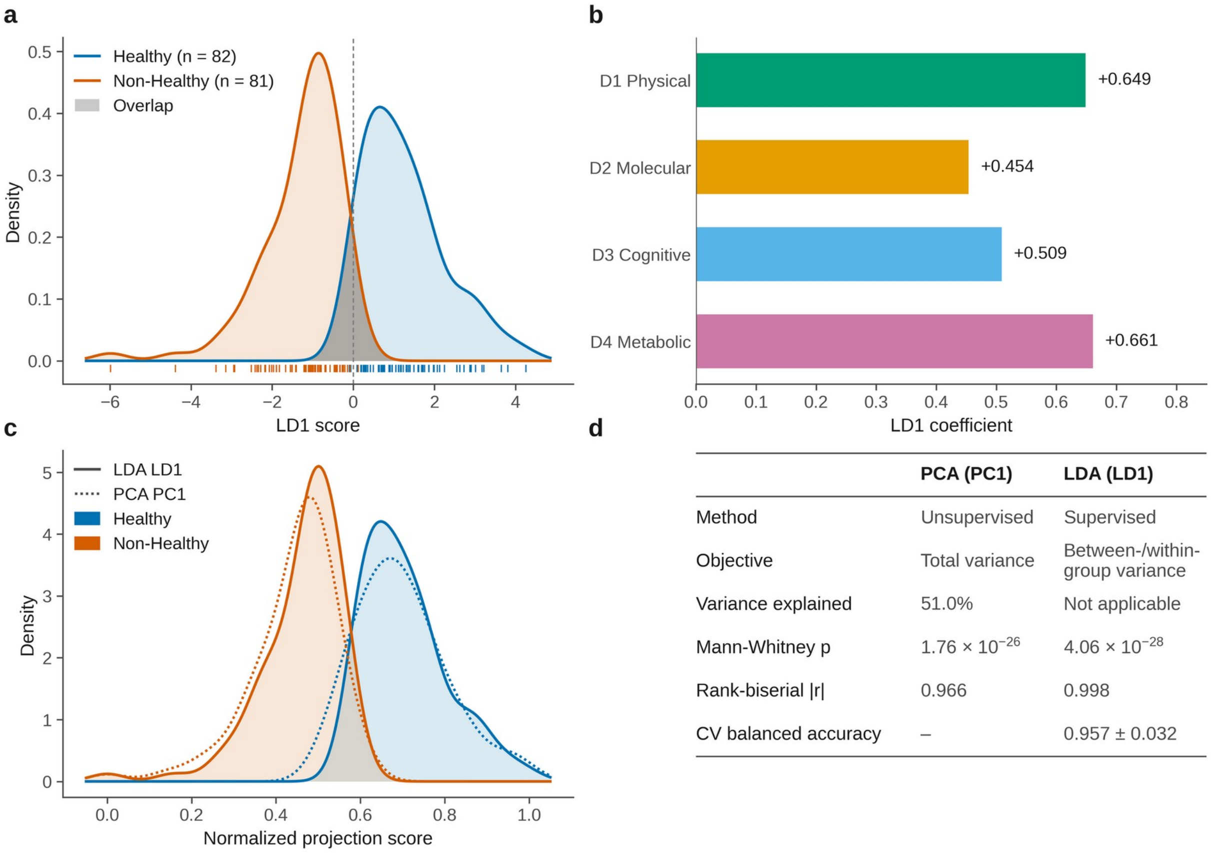



| | PCA (PC1) | LDA (LD1) |
|---|---|---|
| Method | Unsupervised | Supervised |
| Objective | Total variance | Between-/within-group variance |
| Variance explained | 51.0% | Not applicable |
| Mann-Whitney p | $1.76 \times 10^{-26}$ | $4.06 \times 10^{-28}$ |
| Rank-biserial \|r\| | 0.966 | 0.998 |
| CV balanced accuracy | – | 0.957 ± 0.032 |

**Fig. S4** Supervised (Linear Discriminant Analysis, LDA) versus unsupervised (Principal Component Analysis, PCA) separation of CHLI phenotypic groups across the four standardized domain scores (N = 163). (a) Kernel density distributions of LD1 scores by phenotypic group (Healthy vs. Non-Healthy); rug plots show individual observations and grey shading the overlap region between distributions. (b) Standardized LDA coefficients (scalings) per domain on LD1, computed after z-score normalization of the domain scores to make them comparable; all four domains contribute comparably (range 0.454 to 0.661), with D4 metabolic-nutritional the highest ($\beta = +0.661$), followed by D1 physical function ($\beta = +0.649$), D3 cognitive-psychological ($\beta = +0.509$) and D2 molecular biological aging ($\beta = +0.454$). (c) Normalized PC1 (dotted lines, unsupervised) versus LD1 (solid lines, supervised) group distributions. (d) Comparative summary of the PCA and LDA metrics. CV, 5-fold stratified cross-validation; balanced accuracy accounts for class imbalance. As Section 3.5 explains, this near-equal contribution is a property of how the label is defined and is reproduced by pure noise, so it is reported as a diagnostic and not as evidence of phenotypic separation
