## Supplementary Table S4 for "The Centenarians Healthy Longevity Index: A Multidimensional Framework for Phenotypic Characterization of Successful Aging"

**Table S4.** Studies identified in a structured literature search on composite indices of healthy or successful aging and on the multidimensional characterization of centenarians and the oldest old. The search was run to place the CHLI in context; it was not a systematic review, and the list is illustrative rather than exhaustive. On 24 September 2026, more than 30 queries were run with an AI assistant (Claude, Anthropic) connected to PubMed, Consensus (an AI-based search engine whose results may not be reproducible) and bioRxiv/medRxiv, complemented by a general web search. The queries combined population terms (centenarians, oldest old, exceptional longevity), construct terms (composite index, multidomain score, successful aging, intrinsic capacity), named centenarian cohorts (New England, CLHLS, Hainan, Tokyo, Georgia, Leiden 85-plus, Heidelberg, Oporto, IMUSCE, Vitality 90+ and Nicoya), and the three markers of domain D2 (mitochondrial DNA copy number, telomere length and phenotypic age). The exact query strings and the number of records retrieved from each source were not logged, and no formal screening log was kept, so the search cannot be reproduced in full. Each study was coded from its title, abstract and PubMed record. The initial coding was done with the assistance of the same AI tool and checked against the abstracts by one author (V.A.). It was then compared with an independent blind recoding by a second AI agent, done from the abstracts with rules written before the initial codes were read; agreement (Cohen's kappa, criterion met versus not met) ranged from 0.26 for the molecular domain to 1.00 for the centenarian and Latin American criteria. Disagreements were resolved by V.A. with the following definitions, which were then applied to all 40 studies. Centenarians: Y, centenarians are the study population or a defined group within it (samples of near-centenarians and centenarians included); P, a general older sample whose age range reaches 100 years, without a centenarian group; –, no participants aged 100 years or more described. Composite index: Y, a single score that combines two or more health domains (physical, functional, cognitive, psychological, social or biological); P, a rule-based classification, a latent typology or cluster solution, or a composite restricted to one domain (for example a molecular clock, a set of biomarker scores or a cognitive composite); –, no composite. Molecular domain: a measure made in a biospecimen, including routine clinical biochemistry, consistent with domain D4 of the CHLI; Y, the measure is a component of the composite; P, it is measured but analyzed alongside the composite or without one; –, none reported; NR, the abstract does not state whether the composite includes biospecimen measures. Latin America: country of recruitment as stated in the abstract or, when not stated, in the first author's affiliation (Duarte et al., 2017). Mortality: Y, the composite (or the main measure when there is no composite) was tested against subsequent mortality or survival; P, survival to an age threshold, or mortality not linked to the composite; –, no mortality outcome. Of the 40 studies, 23 included centenarians; 3 of these built a multidomain composite index, and none of the three included a molecular domain within the index. Arai et al. (2015) combined biomarker z-scores by biological system in centenarians, which is a single-domain composite under these rules. Eight of the 40 studies, 7 of them in centenarians, were conducted in Latin America; none of the 7 built a multidomain composite index. Studies are grouped by these criteria and, within each group, ordered by the molecular criterion and then by year. N is the number of centenarians when the abstract reports them as a separate group and otherwise the total number of participants, as stated in the abstract (in figures or in words); the age column refers to the same group. Years are those of the journal issue as indexed in PubMed. Bibliographic data were verified against PubMed on 24 November 2026.

| No. | Study | Country | Cohort | N | Age (years) | Index domains or measures | Centenarians | Composite index | Molecular domain | Latin America | Mortality |
|---|---|---|---|---|---|---|---|---|---|---|---|
| **Centenarian cohorts with a composite multidomain index (n = 3)** | | | | | | | | | | | |
| 1 | Bacalini (2021) | Italy | Italian semi-supercentenarians | NR | ≥105 | Frailty index and epigenetic clocks | Y | Y | P | – | – |
| 2 | Cheung (2016) | Hong Kong | Hong Kong Centenarian Study | 120 | 95–108 | Four domains: physical-functional, psychological-cognitive, social/family, economic | Y | Y | P | – | – |

| No. | Study | Country | Cohort | N | Age (years) | Index domains or measures | Centenarians | Composite index | Molecular domain | Latin America | Mortality |
|---|---|---|---|---|---|---|---|---|---|---|---|
| 3 | Kwan (2015) | Hong Kong | Hong Kong Centenarian Study | 124 | 95–108 | Frailty index (FI-32) plus psychological, social, environmental and economic items | Y | Y | – | – | – |
| **Other studies in centenarians (n = 20)** | | | | | | | | | | | |
| 4 | Monti (2026) | USA | New England Centenarian Study | 213 | Extreme longevity | Metabolomic clock (>1,400 metabolites) | Y | P | Y | – | Y |
| 5 | Sebastiani (2021) | USA | New England Centenarian Study | 77 | ≥100 | Proteomic signatures, including SASP | Y | P | Y | – | Y |
| 6 | Arai (2015) | Japan | TOOTH; TCS; JSS | 684 | ≥100 | Biomarker z-scores for six biological systems: hematopoiesis, inflammation, lipid and glucose metabolism, liver, kidney, cellular senescence | Y | P | Y | – | Y |
| 7 | Lozada-Martinez (2026) | Colombia | Colombian Centenarian Project | 160 | ≥100 | Demographic, clinical, functional, cognitive and biological characteristics | Y | – | P | Y | – |
| 8 | Gómez Salas (2024) | Costa Rica | Nicoya Peninsula | 120 | ≥100 | Anthropometric, biochemical and dietary (dietary diversity index) | Y | P | P | Y | – |
| 9 | Murata (2024) | Sweden | AMORIS | 1,224 | ≥100 | Blood biomarker profiles from age 65 | Y | – | P | – | P |
| 10 | Añé-Kourí (2023) | Cuba | Cuban centenarians | 43 | ≥100 | Immunophenotype, comorbidity, frailty and blood chemistry | Y | – | P | Y | – |
| 11 | Beker (2021) | Netherlands | 100-plus Study | 330 | ≥100 | Six-domain cognitive composite; Alzheimer neuropathology; APOE | Y | P | P | – | – |
| 12 | Madrigal-Leer (2020) | Costa Rica | Nicoya Peninsula | 43 | ≥100 | Four domains: clinical, functional, mental, social; laboratory tests | Y | – | P | Y | – |
| 13 | Santos-Lozano (2020) | Spain | Spanish centenarians | 9 | 100–103 | Proteome, stratified by ambulatory capacity | Y | – | P | – | – |
| 14 | Duarte (2017) | Brazil | Ribeirão Preto | NR | ≥100 | Comprehensive geriatric assessment, cardiovascular risk and inflammatory markers | Y | – | P | Y | – |
| 15 | Anaya (2026) | Colombia | Colombian Centenarians Alliance | 152 | ≥100 | Functional, cognitive, psychosocial and nutritional factors (LASSO) | Y | – | – | Y | – |
| 16 | Shum (2024) | Hong Kong | HK Centenarian Study 2 | 146 | ≥95 | 11 indicators: mobility, cognition, functional health | Y | P | – | – | – |
| 17 | Uittenhove (2024) | Germany | 2nd Heidelberg Centenarian Study | 112 | ≈100 | Functional (PADL/IADL), cognitive (MMSE) and depressive symptoms (GDS) | Y | P | – | – | – |
| 18 | Alvarez (2021) | Denmark | Danish birth cohorts 1895, 1905, 1910 | NR | ≥100 | Latent classes of health | Y | P | – | – | Y |
| 19 | Valdés-Corchado (2017) | Mexico | Mexico City | 393 | ≥100 | Sociodemographic, health status, basic and instrumental ADL | Y | – | – | Y | – |
| 20 | Araújo (2016) | Portugal | Oporto Centenarian Study | NR | ≥100 | Rowe and Kahn criteria: disease, cognition, physical function, engagement | Y | P | – | – | – |
| 21 | Willcox (2007) | Japan | Okinawa Centenarian Study | 22 | ≥100 | Inoue index: physical, sensory and cognitive functions | Y | P | – | – | – |
| 22 | Motta (2005) | Italy | IMUSCE | 602 | ≥100 | Clinical status, MMSE, ADL and IADL | Y | P | – | – | – |
| 23 | Evert (2003) | USA | New England Centenarian Study | 424 | ≥100 | Morbidity typology (survivors, delayers, escapers) | Y | – | – | – | – |
| **Studies not restricted to centenarians (n = 17)** | | | | | | | | | | | |

| No. | Study | Country | Cohort | N | Age (years) | Index domains or measures | Centenarians | Composite index | Molecular domain | Latin America | Mortality |
|---|---|---|---|---|---|---|---|---|---|---|---|
| 24 | Tay (2025) | Singapore | SG90 | 433 | Median 88.6 | 18 DNA-methylation clocks and 9 physical-function measures | – | P | Y | – | – |
| 25 | Diaz-Toro (2024) | Chile | National Health Survey | 847 | ≥60 | HAI (five indicators) and frailty index (36 items) | – | Y | Y | Y | Y |
| 26 | Yeri (2019) | USA | Health ABC | 291 | Median 73 | Healthy Aging Index (HAI) and metabolites | – | Y | Y | – | P |
| 27 | Wu (2017) | USA | NHANES | 2,451 | ≥60 | Five components: systolic BP, DSST, cystatin C, glucose, respiratory function | – | Y | Y | – | Y |
| 28 | McCabe (2016) | USA | Framingham Offspring | 934 | ≥60 | Modified HAI plus heart rate and CRP | – | Y | Y | – | Y |
| 29 | Sanders (2014) | USA | CHS; LLFS | NR | ≥65 | Five components: systolic BP, vital capacity, creatinine, glucose, 3MSE | – | Y | Y | – | Y |
| 30 | Yao (2025) | USA | Health ABC | 2,015 | Mean 73.6 | HAI (five systems) and metabolome | – | Y | P | – | Y |
| 31 | Kuiper (2023) | Netherlands | Two prospective cohorts | 3,222 | NR | GrimAge, MetaboHealth and clinical biological age | – | Y | P | – | Y |
| 32 | Kim (2025) | South Korea | KFACS | 2,303 | 70–84 | Five domains: physical, cognitive, social, psychological, physiological | – | Y | NR | – | Y |
| 33 | Cosco (2015) | UK | MRC CFAS | 740 | ≥65 | Physiological and psychosocial components | – | Y | NR | – | – |
| 34 | Kim (2026) | South Korea | KFACS | 2,986 | ≥70 | 25-item multidimensional HAI | – | Y | – | – | Y |
| 35 | Qi (2024) | Netherlands | LASA | NR | 57 to >90 | Five intrinsic-capacity domains (18 indicators) | – | Y | – | – | – |
| 36 | Miķelsone (2023) | Latvia, Iceland | SHARE wave 8; HL20 | 1,453 | ≥50 | Subscales: autonomy, health, well-being, activities | – | Y | – | – | – |
| 37 | Plugge (2021) | Germany | NRW80+ | 1,863 | 80–102 | Rowe and Kahn criteria, objective and subjective | P | P | – | – | – |
| 38 | Nosraty (2012) | Finland | Vitality 90+ | 1,283 | ≥90 | Six models: physical, social, psychological | – | P | – | – | – |
| 39 | Chou (2002) | Hong Kong | Community sample | 1,106 | ≥60 | Four domains: functional, affective, cognitive, productive engagement | – | P | – | – | – |
| 40 | von Faber (2001) | Netherlands | Leiden 85-plus | 599 | 85 | Four domains: physical, social, psychocognitive, well-being | – | P | – | – | – |

Y, criterion met; P, partially met; –, not met; NR, not reported in the abstract. The definition of each code for each criterion is given in the legend. Cohort names are those given by the original studies. ADL, activities of daily living; APOE, apolipoprotein E; BP, blood pressure; CRP, C-reactive protein; DSST, Digit Symbol Substitution Test; FI-32, 32-item frailty index; GDS, Geriatric Depression Scale; HAI, Healthy Aging Index; IADL, instrumental activities of daily living; LASSO, least absolute shrinkage and selection operator; MMSE, Mini-Mental State Examination; PADL, personal activities of daily living; SASP, senescence-associated secretory phenotype; 3MSE, Modified Mini-Mental State Examination.

### References for Table S4


1. Bacalini MG, Gentilini D, Monti D, et al. No association between frailty index and epigenetic clocks in Italian semi-supercentenarians. Mech Ageing Dev. 2021. https://doi.org/10.1016/j.mad.2021.111514. PMID 34098514.

2. Cheung KS, Lau BH. Successful aging among Chinese near-centenarians and centenarians in Hong Kong: a multidimensional and interdisciplinary approach. Aging Ment Health. 2016. https://doi.org/10.1080/13607863.2015.1078281. PMID 26313933.

3. Kwan JS, Lau BH, Cheung KS. Toward a Comprehensive Model of Frailty: An Emerging Concept From the Hong Kong Centenarian Study. J Am Med Dir Assoc. 2015. https://doi.org/10.1016/j.jamda.2015.03.005. PMID 25858282.

4. Monti S, Lustgarten MS, Huang Z, et al. Metabolomic signatures of extreme old age: findings from the New England Centenarian Study. Geroscience. 2026. https://doi.org/10.1007/s11357-026-02174-2. PMID 41888502.

5. Sebastiani P, Federico A, Morris M, et al. Protein signatures of centenarians and their offspring suggest centenarians age slower than other humans. Aging Cell. 2021. https://doi.org/10.1111/acel.13290. PMID 33512769.

6. Arai Y, Martin-Ruiz CM, Takayama M, et al. Inflammation, But Not Telomere Length, Predicts Successful Ageing at Extreme Old Age: A Longitudinal Study of Semi-supercentenarians. EBioMedicine. 2015. https://doi.org/10.1016/j.ebiom.2015.07.029. PMID 26629551.

7. Lozada-Martinez ID, Castelblanco-Toro SM, Salazar-Uribe JC, et al. Health status characteristics and aging determinants of centenarians in Colombia: a real-life expanded cohort profile description. BMC Geriatr. 2026. https://doi.org/10.1186/s12877-026-07198-z. PMID 41749124.

8. Gómez Salas G, Arriola Aguirre R, Vindas Meza L, et al. [Dietary diversity, anthropometric status and biochemical profile of centenarians of the Nicoya Peninsula, Costa Rica, and their offspring]. Rev Esp Geriatr Gerontol [in Spanish]. 2024. https://doi.org/10.1016/j.regg.2024.101513. PMID 38964265.

9. Murata S, Ebeling M, Meyer AC, et al. Blood biomarker profiles and exceptional longevity: comparison of centenarians and non-centenarians in a 35-year follow-up of the Swedish AMORIS cohort. Geroscience. 2024. https://doi.org/10.1007/s11357-023-00936-w. PMID 37726432.

10. Añé-Kourí AL, Ledón N, Ramos MB, et al. Association among Terminally Differentiated T Cells, Frailty, and Dependency in a Group of Cuban Centenarians. Gerontology. 2023. https://doi.org/10.1159/000525062. PMID 35728563.

11. Beker N, Ganz A, Hulsman M, et al. Association of Cognitive Function Trajectories in Centenarians With Postmortem Neuropathology, Physical Health, and Other Risk Factors for Cognitive Decline. JAMA Netw Open. 2021. https://doi.org/10.1001/jamanetworkopen.2020.31654. PMID 33449094.

12. Madrigal-Leer F, Martìnez-Montandòn A, Solìs-Umaña M, et al. Clinical, functional, mental and social profile of the Nicoya Peninsula centenarians, Costa Rica, 2017. Aging Clin Exp Res. 2020. https://doi.org/10.1007/s40520-019-01176-9. PMID 30919261.

13. Santos-Lozano A, Valenzuela PL, Llavero F, et al. Successful aging: insights from proteome analyses of healthy centenarians. Aging (Albany NY). 2020. https://doi.org/10.18632/aging.102826. PMID 32100723.

14. Duarte PO, Duarte MGF, Pelichek A, et al. Cardiovascular risk factors and inflammatory activity among centenarians with and without dementia. Aging Clin Exp Res. 2017. https://doi.org/10.1007/s40520-016-0603-9. PMID 27377066.

15. Anaya JM, Guillen-Burgos HF, Lozada-Martinez ID, et al. Multidimensional Factors Associated With Depressive Symptoms in Colombian Centenarians. Am J Geriatr Psychiatry. 2026. https://doi.org/10.1016/j.jagp.2026.07.009. PMID 42603766.

16. Shum EN, Lau BH, Cheung KS, et al. Multiple Roads to Success: A Latent Class Analysis on Successful Ageing Among Hong Kong Near-Centenarians and Centenarians (NCC). Int J Aging Hum Dev. 2024. https://doi.org/10.1177/00914150231208681. PMID 37904549.

17. Uittenhove K, Lampraki C, da Rocha CG, et al. Profiles of centenarians' functioning: linking functional and cognitive capacity with depressive symptoms. BMC Geriatr. 2024. https://doi.org/10.1186/s12877-024-05036-8. PMID 38783188.

18. Alvarez JA, Medford A, Strozza C, et al. Stratification in health and survival after age 100: evidence from Danish centenarians. BMC Geriatr. 2021. https://doi.org/10.1186/s12877-021-02326-3. PMID 34210289.

19. Valdés-Corchado P, Ruiz-Hernández A, Pérez-Moreno A, et al. Sociodemographic and Clinical Characteristics of Centenarians in Mexico City. Biomed Res Int. 2017. https://doi.org/10.1155/2017/7195801. PMID 28904969.

20. Araújo L, Ribeiro O, Teixeira L, et al. Successful aging at 100 years: the relevance of subjectivity and psychological resources. Int Psychogeriatr. 2016. https://doi.org/10.1017/S1041610215001167. PMID 26205318.

21. Willcox DC, Willcox BJ, Shimajiri S, et al. Aging gracefully: a retrospective analysis of functional status in Okinawan centenarians. Am J Geriatr Psychiatry. 2007. https://doi.org/10.1097/JGP.0b013e31803190cc. PMID 17322136.

22. Motta M, Bennati E, Ferlito L, et al. Successful aging in centenarians: myths and reality. Arch Gerontol Geriatr. 2005. https://doi.org/10.1016/j.archger.2004.09.002. PMID 15814158.

23. Evert J, Lawler E, Bogan H, et al. Morbidity profiles of centenarians: survivors, delayers, and escapers. J Gerontol A Biol Sci Med Sci. 2003. https://doi.org/10.1093/gerona/58.3.m232. PMID 12634289.

24. Tay J, Wang W, Guan L, et al. The Association of Physical Function and Physical Performance With DNA Methylation Clocks in Oldest-Old Living in Singapore-The SG90 Cohort. J Gerontol A Biol Sci Med Sci. 2025. https://doi.org/10.1093/gerona/glaf022. PMID 39869450.

25. Diaz-Toro F, Nazar G, Araya AX, et al. Predictive ability of both the healthy aging index and the frailty index for all-cause mortality. Geroscience. 2024. https://doi.org/10.1007/s11357-024-01097-0. PMID 38388917.

26. Yeri A, Murphy RA, Marron MM, et al. Metabolite Profiles of Healthy Aging Index Are Associated With Cardiovascular Disease in African Americans: The Health, Aging, and Body Composition Study. J Gerontol A Biol Sci Med Sci. 2019. https://doi.org/10.1093/gerona/glx232. PMID 29253112.

27. Wu C, Smit E, Sanders JL, et al. A Modified Healthy Aging Index and Its Association with Mortality: The National Health and Nutrition Examination Survey, 1999-2002. J Gerontol A Biol Sci Med Sci. 2017. https://doi.org/10.1093/gerona/glw334. PMID 28329253.

28. McCabe EL, Larson MG, Lunetta KL, et al. Association of an Index of Healthy Aging With Incident Cardiovascular Disease and Mortality in a Community-Based Sample of Older Adults. J Gerontol A Biol Sci Med Sci. 2016. https://doi.org/10.1093/gerona/glw077. PMID 27117172.

29. Sanders JL, Minster RL, Barmada MM, et al. Heritability of and mortality prediction with a longevity phenotype: the healthy aging index. J Gerontol A Biol Sci Med Sci. 2014. https://doi.org/10.1093/gerona/glt117. PMID 23913930.

30. Yao S, Marron MM, Tian Q, et al. Metabolomic Pathways of Inflammation and Mitochondrial Dysfunction Are Related to Worsening Healthy Aging Index and Mortality. J Gerontol A Biol Sci Med Sci. 2025. https://doi.org/10.1093/gerona/glaf057. PMID 40152499.

31. Kuiper LM, Polinder-Bos HA, Bizzarri D, et al. Epigenetic and Metabolomic Biomarkers for Biological Age: A Comparative Analysis of Mortality and Frailty Risk. J Gerontol A Biol Sci Med Sci. 2023. https://doi.org/10.1093/gerona/glad137. PMID 37303208.

32. Kim J, Lee Y, Kim E, et al. Association of the Healthy Aging Index with all-cause mortality: Results from the Korean Frailty and Aging Cohort Study. Exp Gerontol. 2025. https://doi.org/10.1016/j.exger.2025.112925. PMID 41062004.

33. Cosco TD, Stephan BC, Brayne C. Validation of an a priori, index model of successful aging in a population-based cohort study: the successful aging index. Int Psychogeriatr. 2015. https://doi.org/10.1017/S1041610215000708. PMID 25990513.

34. Kim E, Lee Y, Kim J, et al. Development of a Healthy Aging Index and analysis of healthy aging trajectories over a 6-year period using the Korean Frailty and Aging Cohort Study. Gerontologist. 2026. https://doi.org/10.1093/geront/gnag142. PMID 42319896.

35. Qi Y, Schaap LA, Schalet BD, et al. The development of intrinsic capacity measures for longitudinal research: The Longitudinal Aging Study Amsterdam. Exp Gerontol. 2024. https://doi.org/10.1016/j.exger.2024.112599. PMID 39366460.

36. Miķelsone M, Reine I, Tomsone S, et al. Construction of healthy aging index from two different datasets. Front Public Health. 2023. https://doi.org/10.3389/fpubh.2023.1231779. PMID 37744491.

37. Plugge M. Successful ageing in the oldest old: objectively and subjectively measured evidence from a population-based survey in Germany. Eur J Ageing. 2021. https://doi.org/10.1007/s10433-021-00609-7. PMID 34786015.

38. Nosraty L, Sarkeala T, Hervonen A, et al. Is there successful aging for nonagenarians? The vitality 90+ study. J Aging Res. 2012. https://doi.org/10.1155/2012/868797. PMID 23125931.

39. Chou KL, Chi I. Successful aging among the young-old, old-old, and oldest-old Chinese. Int J Aging Hum Dev. 2002. https://doi.org/10.2190/9K7T-6KXM-C0C6-3D64. PMID 12003497.

40. von Faber M, Bootsma-van der Wiel A, van Exel E, et al. Successful aging in the oldest old: Who can be characterized as successfully aged? Arch Intern Med. 2001. https://doi.org/10.1001/archinte.161.22.2694. PMID 11732934.
