## Supplementary Methods S1 and Table S5: implementation of the CHLI tool for "The Centenarians Healthy Longevity Index: A Multidimensional Framework for Phenotypic Characterization of Successful Aging"

### Supplementary Methods S1. Implementation of the CHLI tool

**Architecture.** The method described in Sections 2.5 and 2.6 is implemented once and used by three components: a Python package (chli; Python ≥ 3.9, with numpy, pandas, scipy, scikit-learn and openpyxl), a web calculator and a guided tour. The web calculator re-implements the same steps in JavaScript and runs in the browser; the participant table is read and processed on the user's computer and is not sent to a server. A configuration file in JSON format, shared by the package and the calculator, assigns each column of the user's table to a domain, declares its direction (higher is better or higher is worse), any transformation (for BMI, the negative absolute distance to a target value) and whether each domain is reflective or formative. The configuration used in this article is distributed with the tool, which is available at https://github.com/jviviana04-coder/chli-index (version 1.0.0 archived in Zenodo, https://doi.org/10.5281/zenodo.24693357); the calculator and the guided tour run at https://jviviana04-coder.github.io/chli-index/.

**Reading the data.** Both implementations apply the same rules. A cell is read as a number only when it is a plain number or a number with a decimal comma (for example 12,5); values with thousands separators, units or text are not interpreted, are treated as missing and are listed in the report so that the file can be corrected. Empty cells and common missing-value codes (NA, N/A, NaN, NULL, None, #N/A, "." and "-") are treated as missing without a warning. Completely empty rows are ignored; repeated column names and rows with more cells than the header stop the analysis with an explanatory message. Comma, semicolon and tab delimiters are detected from the header line.

**Construction steps.** Within each domain, variables with fewer than three observed values or without variation are excluded with a warning, and the remaining variables are oriented and standardized. In reflective domains, variables with more than 30% missing values are excluded, and the corrected item-total correlation is computed on complete cases as the Spearman correlation between each variable and the sum of the others; variables below 0.20 are removed in a single pass. Cronbach's alpha (with a percentile bootstrap 95% confidence interval, 2,000 replications, fixed seed 20261020) and McDonald's omega are reported for the retained variables. After per-variable median imputation, reflective domains are summarized by the first principal component, whose sign is set so that it correlates positively with the mean of the oriented variables; formative domains are summarized by the mean of their standardized variables. Domain scores are standardized, CHLI_equal is their mean, and CHLI_pca2 is the first component of a second-level PCA. Phenotypic labels follow Section 2.6.5: tertile and median cut-points are computed by linear interpolation and compared with scores rounded to ten decimal places, so that a score lying on a cut-point is assigned by the rule as written. If both tertile cut-points coincide, the Healthy label takes precedence. Participants with no observed value in any domain are kept in the output with empty scores.

**Outputs.** The tool returns a table with the domain scores, CHLI_equal, CHLI (CHLI_equal restandardized), CHLI_pca2, the two phenotypic labels and the number of observed variables per domain, together with a report in JSON and in plain language. The report lists the variables excluded at each step and the reason, the reliability statistics and explained variance of each domain, the inter-domain correlations, the effect of removing each domain, the cut-points and group sizes, and any cells that could not be read.

**Verification.** The tool is accompanied by 62 automated tests. They cover the reading rules and the edge cases above, a synthetic example cohort, the identity of the results of the web calculator and the package (on the synthetic cohort and on the original dataset), and the reproduction of the published estimates from the original dataset. Table S5 compares each estimate reported in this article with the value returned by the package. The tests that use the original dataset run only when the path to that file is provided, because the individual data are not distributed with the tool.

**Table S5.** Reproduction of the published estimates by the CHLI tool. Each estimate reported in the text and tables of this article is compared with the value returned by the chli package (version 1.0.0) run on the original dataset with the configuration used in this study. Package values are rounded to the number of decimals reported in the text. "Reproduced" means that the rounded values are identical.

| Quantity | Where | Article | Package | Difference | Status |
|---|---|---|---|---|---|
| **Reliability (Section 2.5.1)** | | | | | |
| D1 Cronbach alpha | 2.5.1 | 0.874 | 0.874 | 0 | Reproduced |
| D1 alpha, 95% CI lower | 2.5.1 | 0.839 | 0.839 | 0 | Reproduced |
| D1 alpha, 95% CI upper | 2.5.1 | 0.900 | 0.900 | 0 | Reproduced |
| D1 McDonald omega | 2.5.1 | 0.876 | 0.876 | 0 | Reproduced |
| D2 Cronbach alpha | 2.5.1 | 0.137 | 0.137 | 0 | Reproduced |
| D2 alpha, 95% CI lower | 2.5.1 | −0.248 | −0.248 | 0 | Reproduced |
| D2 alpha, 95% CI upper | 2.5.1 | 0.398 | 0.398 | 0 | Reproduced |
| D2 McDonald omega | 2.5.1 | 0.269 | 0.269 | 0 | Reproduced |
| D3 Cronbach alpha | 2.5.1 | 0.768 | 0.768 | 0 | Reproduced |
| D3 alpha, 95% CI lower | 2.5.1 | 0.696 | 0.696 | 0 | Reproduced |
| D3 alpha, 95% CI upper | 2.5.1 | 0.816 | 0.816 | 0 | Reproduced |
| D3 McDonald omega | 2.5.1 | 0.772 | 0.772 | 0 | Reproduced |
| D4 Cronbach alpha | 2.5.1 | 0.625 | 0.625 | 0 | Reproduced |
| D4 alpha, 95% CI lower | 2.5.1 | 0.492 | 0.492 | 0 | Reproduced |
| D4 alpha, 95% CI upper | 2.5.1 | 0.713 | 0.713 | 0 | Reproduced |
| D4 McDonald omega | 2.5.1 | 0.643 | 0.643 | 0 | Reproduced |
| D1 complete cases (n) | Figure S3 | 146 | 146 | 0 | Reproduced |
| D2 complete cases (n) | Figure S3 | 83 | 83 | 0 | Reproduced |
| D3 complete cases (n) | Figure S3 | 129 | 129 | 0 | Reproduced |
| D4 complete cases (n) | Figure S3 | 115 | 115 | 0 | Reproduced |
| Item-total rho, GAI-SF (removed) | 2.5.1 | 0.087 | 0.087 | 0 | Reproduced |
| Item-total rho, Vitamin D (removed) | 2.5.1 | 0.139 | 0.139 | 0 | Reproduced |
| Item-total rho, Vitamin B12 (removed) | 2.5.1 | −0.064 | −0.064 | 0 | Reproduced |
| Item-total rho, Serum creatinine (removed) | 2.5.1 | −0.042 | −0.042 | 0 | Reproduced |
| D3 alpha before screening | 3.1 | 0.691 | 0.691 | 0 | Reproduced |
| D4 alpha before screening | 3.1 | 0.471 | 0.471 | 0 | Reproduced |
| D2 inter-item r, mtDNA-CN with telomere length d | 3.1 | 0.298 | 0.298 | 0 | Reproduced |
| D2 inter-item r, mtDNA-CN with phenotypic age residual d | 3.1 | −0.067 | −0.067 | 0 | Reproduced |
| D2 inter-item r, telomere length with phenotypic age residual d | 3.1 | −0.065 | −0.065 | 0 | Reproduced |
| D2 mean inter-item r d | 2.5.1 | 0.055 | 0.055 | 0 | Reproduced |
| **Missing data (Section 2.5)** | | | | | |
| D1 mean missingness, retained items (%) | 2.5 | 2.2 | 2.2 | 0 | Reproduced |
| D3 mean missingness, retained items (%) | 2.5 | 8.6 | 8.6 | 0 | Reproduced |
| D4 mean missingness, retained items (%) | 2.5 | 10.4 | 10.4 | 0 | Reproduced |
| D2 missingness, mtDNA-CN (%) | 2.5 | 10 | 10 | 0 | Reproduced |
| D2 missingness, Leukocyte telomere length (%) | 2.5 | 29 | 29 | 0 | Reproduced |
| D2 missingness, Phenotypic age residual (%) | 2.5 | 31 | 31 | 0 | Reproduced |
| **Intra-domain aggregation (Section 3.1, Table S2)** | | | | | |
| D1 PC1 explained variance (%) | 3.1 | 61.6 | 61.6 | 0 | Reproduced |
| D3 PC1 explained variance (%) | 3.1 | 45.3 | 45.3 | 0 | Reproduced |
| D4 PC1 explained variance (%) | 3.1 | 37.7 | 37.7 | 0 | Reproduced |
| D3 PC1 variance before screening (%) | 3.1 | 37.6 | 37.6 | 0 | Reproduced |
| D4 PC1 variance before screening (%) | 3.1 | 24.3 | 24.3 | 0 | Reproduced |
| D2 descriptive PCA, axis 1 (%) | 3.1 | 42.0 | 42.0 | 0 | Reproduced |
| D2 descriptive PCA, axis 2 (%) | 3.1 | 30.2 | 30.2 | 0 | Reproduced |
| D2 descriptive PCA, axis 3 (%) | 3.1 | 27.8 | 27.8 | 0 | Reproduced |
| D1 loading, SPPB | Table S2 | 0.455 | 0.455 | 0 | Reproduced |
| D1 loading, Barthel index | Table S2 | 0.453 | 0.453 | 0 | Reproduced |
| D1 loading, Lawton-Brody scale | Table S2 | 0.408 | 0.408 | 0 | Reproduced |
| D1 loading, Sarcopenia classification | Table S2 | 0.388 | 0.388 | 0 | Reproduced |
| D1 loading, Frailty score | Table S2 | 0.380 | 0.380 | 0 | Reproduced |
| D1 loading, Handgrip dynamometry | Table S2 | 0.356 | 0.356 | 0 | Reproduced |
| D3 loading, CDR-SB | Table S2 | 0.511 | 0.511 | 0 | Reproduced |
| D3 loading, Yesavage GDS | Table S2 | 0.494 | 0.494 | 0 | Reproduced |
| D3 loading, SWLS | Table S2 | 0.468 | 0.468 | 0 | Reproduced |
| D3 loading, MMSE | Table S2 | 0.454 | 0.454 | 0 | Reproduced |
| D3 loading, ISI | Table S2 | 0.263 | 0.263 | 0 | Reproduced |
| D4 loading, MNA | Table S2 | 0.596 | 0.596 | 0 | Reproduced |

| Quantity | Where | Article | Package | Difference | Status |
| --- | --- | --- | --- | --- | --- |
| D4 loading, BMI, distance to optimum | Table S2 | 0.582 | 0.582 | 0 | Reproduced |
| D4 loading, Hemoglobin | Table S2 | 0.392 | 0.392 | 0 | Reproduced |
| D4 loading, Serum albumin | Table S2 | 0.373 | 0.373 | 0 | Reproduced |
| D4 loading, CRP | Table S2 | 0.115 | 0.115 | 0 | Reproduced |
| **Inter-domain structure (Section 3.2, Table 2, Figures S1-S2)** | | | | | |
| Spearman rho D1-D2 | Table 2 | 0.089 | 0.089 | 0 | Reproduced |
| Spearman rho D1-D3 | Table 2 | 0.612 | 0.612 | 0 | Reproduced |
| Spearman rho D1-D4 | Table 2 | 0.541 | 0.541 | 0 | Reproduced |
| Spearman rho D2-D3 | Table 2 | 0.031 | 0.031 | 0 | Reproduced |
| Spearman rho D2-D4 | Table 2 | 0.084 | 0.084 | 0 | Reproduced |
| Spearman rho D3-D4 | Table 2 | 0.359 | 0.359 | 0 | Reproduced |
| Second-level PC1 variance (%) | 2.6.4 | 51.0 | 51.0 | 0 | Reproduced |
| Second-level PC1 loading, D1 | 2.6.4 | 0.602 | 0.602 | 0 | Reproduced |
| Second-level PC1 loading, D2 | 2.6.4 | 0.143 | 0.143 | 0 | Reproduced |
| Second-level PC1 loading, D3 | 2.6.4 | 0.559 | 0.559 | 0 | Reproduced |
| Second-level PC1 loading, D4 | 2.6.4 | 0.552 | 0.552 | 0 | Reproduced |
| Second-level PC2 variance (%) b | Figure S1 | 24.5 | 24.5 | 0 | Reproduced |
| Second-level PC2 loading, D2 b | Figure S1 | 0.986 | 0.986 | 0 | Reproduced |
| PC1 loading of D2, complete cases (n = 83) b | Figure S1 | 0.304 | 0.304 | 0 | Reproduced |
| **Index and phenotypes (Sections 2.6.5, 3.3, 3.6)** | | | | | |
| CHLI_equal, SD | 3.3 | 0.688 | 0.688 | 0 | Reproduced |
| CHLI_equal, minimum | 3.3 | −2.711 | −2.711 | 0 | Reproduced |
| CHLI_equal, maximum | 3.3 | 1.918 | 1.918 | 0 | Reproduced |
| CHLI_equal, median | 3.3 | 0.000 | 0.000 | 0 | Reproduced |
| Spearman rho, CHLI_equal vs CHLI_pca2 | 3.3 | 0.955 | 0.955 | 0 | Reproduced |
| Tertile cut-point P33 | 2.6.5 | −0.300 | −0.300 | 0 | Reproduced |
| Tertile cut-point P67 | 2.6.5 | 0.289 | 0.289 | 0 | Reproduced |
| Tertile group size, Healthy | 3.3 | 55 | 55 | 0 | Reproduced |
| Tertile group size, Intermediate | 3.3 | 53 | 53 | 0 | Reproduced |
| Tertile group size, Non-Healthy | 3.3 | 55 | 55 | 0 | Reproduced |
| Median-split group size, Healthy | 3.3 | 82 | 82 | 0 | Reproduced |
| Median-split group size, Non-Healthy | 3.3 | 81 | 81 | 0 | Reproduced |
| Index without D2 vs full index, rho | 3.6 | 0.921 | 0.921 | 0 | Reproduced |
| Index without D2 vs D2, rho | 3.6 | 0.079 | 0.079 | 0 | Reproduced |
| Index with vs without screening, rho c | 3.1 | 0.999 | 0.999 | 0 | Reproduced |
| Same median-split label with vs without screening (%) c | 3.1 | 96.3 | 96.3 | 0 | Reproduced |

All 90 estimates were reproduced.
